# Psychological resilience in major depressive disorder: Associations with adverse childhood experiences, ceramide-centered lipid remodeling, microbial translocation, and clinical phenotypes

**DOI:** 10.64898/2026.12.11.26370215

**Authors:** Jia Li, Mengqi Niu, Abbas F. Almulla, Yueyang Luo, Yingqian Zhang, Min Wang, Michael Maes

## Abstract

**Background:** The peripheral biological correlates of psychological resilience in major depressive disorder (MDD) remain unclear. We examined how resilience relates to adverse childhood experiences (ACEs), neuroimmune-metabolic-oxidative toxicity (NIMETOX)-related biomarkers, and clinical phenotypes of depression.

**Methods:** This cross-sectional study included 73 patients with MDD and 31 healthy controls. Resilience was assessed using a principal component derived from the Connor–Davidson Resilience Scale. Biomarkers were screened using Boruta, elastic-net regression, and sparse partial least squares (PLS) regression. Associations were examined using PLS regression, multivariable linear regression, and PLS structural equation modeling.

**Results:** Patients with MDD had lower resilience than healthy controls. Higher scores for ceramide-related lipid remodeling (CERLNAPE), microbial translocation, and ACEs, together with younger age, explained 35.3% of the variance in resilience. After adjustment for ACEs and relevant biomarkers, lower resilience was associated with greater neuroticism, affective symptoms, current suicidal ideation, total suicidal behavior, and recurrence of illness. Psychological resilience partially mediated the associations of ACEs and a composite reflecting ceramide-centered lipid remodeling and microbial translocation with affective symptoms, current suicidal ideation, and recurrence of illness.

**Conclusions:** Assessing psychological resilience alongside childhood adversity may help characterize vulnerability to affective symptoms and suicidality in MDD. The lipid and microbial findings provide a rationale for investigating whether interventions targeting ceramide metabolism or host–microbial interactions could enhance psychological resilience.

## Introduction

Major depressive disorder (MDD) is a common, recurrent, multi-system mental disorder characterized by persistent depressed mood and diminished interest or pleasure and accompanied by a broad range of associated manifestations including sleep disturbances, cognitive impairment, somatic symptoms, and suicide-related behaviors (1). With approximately 4.0% of the global population affected by depressive disorders (2), MDD imposes a substantial disease burden (2, 3), as it is associated with higher rates of physical comorbidities (such as cardiovascular disease and metabolic syndrome) (4, 5), increased suicide risk (6), and poorer social functioning (7).

The pathophysiology of MDD involves interacting neuroimmune–metabolic–oxidative stress (NIMETOX) pathway (8, 9). These biological alterations may contribute to the heterogeneous clinical manifestations of MDD, suicidal behaviors, illness recurrence, and functional impairment (10). Childhood trauma and adverse childhood experiences (ACEs) constitute important distal environmental risk factors, whereas recent negative life events and daily stress serve as proximal risk factors that further promote the onset and exacerbation of depression (11, 12). However, not all individuals who have experienced childhood trauma or high levels of recent stress go on to develop MDD, suggesting that important individual protective factors may operate between risk exposure and psychopathological outcomes (13, 14).

Psychological resilience is one such protective factor that is generally understood as the dynamic adaptive capacity and positive psychological quality that enables individuals to maintain, recover, or regain good psychological functioning in the face of stress, trauma, or adversity (14, 15). The Connor–Davidson Resilience Scale (CD-RISC) (16), developed by Connor and Davidson, is currently one of the most widely used instruments for assessing psychological resilience, with higher scores indicating greater resilience. Previous studies have demonstrated that higher CD-RISC scores are associated with lower levels of depression, anxiety, and stress (17, 18). Furthermore, psychological resilience may mediate the effects of childhood adversity on mental health outcomes (19, 20), while also partially mediating the associations of childhood trauma and NIMETOX pathway activation with depressive symptoms (21). These findings suggest that psychological resilience may represent an important psychological dimension linking early-life adversity to individual differences in depressive psychopathology.

Within the NIMETOX framework, extensive biomarker research has implicated neuroimmune activation, metabolic dysregulation, oxidative stress, and gut microbiota dysbiosis in the pathophysiology of MDD (8–10). Although psychological resilience has traditionally been investigated from psychosocial and behavioral perspectives, growing evidence indicates that individual differences in resilience may also have biological correlates. A study of adolescent depression (22) has shown that pseudouridine and lysophosphatidic acid (LPA) (22:6) are the key differential metabolites distinguishing individuals with high from those with low resilience, and that resilience is significantly and positively correlated with the levels of both metabolites, suggesting that individual differences in resilience may be closely tied to specific alterations in lipid metabolism and basal cellular metabolism. However, Yang et al. (23) indicated that, relative to resilience, MDD disease status accounted for a greater share of the variance in amino acid and carbohydrate metabolic disturbance. Neuroimaging studies have further advanced our understanding of the central mechanisms of resilience. Fischer et al. (24) confirmed that the prefrontal–striatal–limbic circuitry subserving cognitive control, emotion regulation and reward processing is the core network through which resilience operates in MDD and buffers negative affect and pathological damage. Other studies have extended the biological investigation of resilience to hypothalamic–pituitary–adrenal (HPA) axis functioning and cortisol regulation (25), autonomic function and heart rate variability (26), and systemic immune-inflammatory responses (27). Collectively, these findings suggest that psychological resilience may have biological correlates across multiple interconnected physiological systems. In particular, it remains unclear which biomarkers within the NIMETOX framework are associated with psychological resilience in adults with MDD and healthy controls, and whether these associations persist when ACEs are taken into account.

Characterizing the multi-dimensional phenome of MDD may better capture its biological heterogeneity than a binary diagnostic classification (28). Within the framework developed by Maes et al., bifactor analysis identified a general factor reflecting the overall severity of depression (OSOD) and a specific factor for physiosomatic symptoms (29). The recurrence of illness index (ROI) captures recurrent depressive episodes and the cumulative burden of suicidality (30). Previous research linked ROI to both OSOD and immune-related neurotoxicity and found that ROI statistically mediated the association between ACEs and OSOD (29, 31). Although Dai and Smith (32) proposed that psychological resilience may buffer the adverse effects of stress on depression, it remains unclear whether its associations differ across depressive phenotypes. Resilience has also been proposed as a mediator between ACEs and depressive symptoms (21), but evidence is limited as to whether it partly mediates the associations of ACEs and NIMETOX-related peripheral biological alterations with specific depressive phenotypes.

Accordingly, the present study aimed to (1) investigate the associations of ACEs and NIMETOX-related peripheral biological markers with psychological resilience in adults with MDD and healthy controls; (2) determine which multidimensional clinical phenotypes of depression, including OSOD, the affective phenome, physiosomatic symptoms, current SI, and ROI, remain associated with psychological resilience after accounting for ACEs and peripheral biological alterations; and (3) examine whether psychological resilience statistically mediates part of the associations of ACEs and NIMETOX-related peripheral biological alterations with these clinical phenotypes.

## Methods

### Participants

This cross-sectional study enrolled 104 participants, including 73 patients with major depressive disorder (MDD) and 31 healthy controls (HCs). Patients were recruited from the Mental Health Center of Sichuan Provincial People’s Hospital (Chengdu, China). All participants were aged 18-65 years. MDD was diagnosed based on DSM-5 criteria and necessitated a 21-item Hamilton Depression Rating Scale (HAMD-21) (33) score exceeding 18. Controls were selected among hospital personnel and their relatives/acquaintances and were matched to patients by sex, age, years of education, and body mass index (BMI).

Participants were excluded from eligibility if they had any neurological condition, including Alzheimer’s disease, Parkinson’s disease, stroke, epilepsy, brain tumors, or multiple sclerosis, or if they had developmental or personality disorders. Subjects were also eliminated if they had significant medical or immune-related illness, such as type 1 diabetes, rheumatoid arthritis, autoimmune disorders, systemic lupus erythematosus, inflammatory bowel disease, chronic obstructive pulmonary disease, psoriasis, or cancer. Furthermore, participants were excluded if they had other major psychiatric disorders, including bipolar disorder, schizoaffective disorder, schizophrenia, organic mental disorders, autism spectrum disorder, or substance use disorders, excluding nicotine dependency. The additional exclusion criteria included pregnancy or breastfeeding; severe allergic reactions in the prior month; infection, surgery, antibiotic use, or frequent probiotic use within the past 3 months; current treatment with corticosteroids, immunosuppressive agents, or other immunomodulatory medications; use of therapeutic-dose antioxidants or omega-3 supplements during the preceding 3 months; and frequent consumption of analgesics. For healthy controls, further exclusion criteria encompassed any present or prior history of MDD, dysthymia, or DSM-5 anxiety disorders, along with a familial history of affective disorders, suicide, or substance use disorders, excluding nicotine dependency. Participants with missing Connor–Davidson Resilience Scale (CD-RISC) data were also excluded from the analyses. All participants or their legal guardians provided written informed consent. This study was approved by the Ethics Committee of Sichuan Provincial People’s Hospital (Ethics (Research) 2024-203), in compliance with the International Guidelines for Human Research Protection and the ethical principles outlined in the Declaration of Helsinki.

### Clinical evaluation

A certified physician conducted semi-structured interviews to collect sociodemographic information and medical, psychiatric, and familial histories. Psychiatric diagnoses were verified using the Mini-International Neuropsychiatric Interview (M.I.N.I.) (34), which assesses a broad range of psychiatric conditions. These included anxiety disorders (social anxiety disorder, panic disorder, generalized anxiety disorder, and agoraphobia), mood-related conditions (depressive episodes, hypomanic episodes, and dysthymia), trauma- and obsessive-compulsive-related disorders, psychotic disorders, eating disorders, alcohol- and non-alcohol-related substance abuse/dependence, and antisocial personality disorder.

The same assessor completed all symptom severity ratings on the same day. The scales and scoring procedures used to derive OSOD, affective symptoms, physiosomatic symptoms, current SI, total SB, and ROI followed Niu et al. (29). **ESF Table 2** summarizes the components used to derive each phenotype. ROI was operationalized as a composite z-score obtained by summing lifetime z-scores for the number of depressive episodes, suicide attempts (SA), and suicidal ideation (SI). ACEs included emotional abuse, physical abuse, sexual abuse, emotional neglect, and physical neglect; the sum of the four non-sexual ACE domains was defined as “Four ACEs” (35). Neuroticism was assessed using the Chinese version of the Big Five Inventory– 2 (BFI-2) (36, 37). Psychological resilience was assessed using the Chinese version of the 25-item Connor-Davidson Resilience Scale (CD-RISC) (16, 38). Participants rated each item based on their experiences over the preceding month using a five-point scale, with higher scores indicating greater psychological resilience.

BMI was computed as weight (kg) divided by height (m) squared, while WC was assessed at the midpoint between the iliac crest and the lower rib edge. MetS was defined according to the 2009 joint interim statement (AHA/NHLBI) (39): MetS was diagnosed when ≥3 of the following criteria were met: (a) WC ≥90 cm (men) or ≥80 cm (women); (b) triglycerides ≥150 mg/dL; (c) HDL-C <40 mg/dL (men) or <50 mg/dL (women); (d) systolic blood pressure ≥130 mmHg or diastolic blood pressure ≥85 mmHg, or antihypertensive treatment; and (e) fasting glucose ≥100 mg/dL or diagnosed diabetes. We also used a MetS ranking based on the number of criteria met.

### NIMETOX biomarkers assays

Fasting venous blood was collected between 06:30 and 08:00. Blood samples for serum and plasma preparation were centrifuged at 3,500 rpm. Serum and plasma aliquots were stored at −80° C until analysis. Fecal samples were also stored at −80 °C. **ESF Table 1** describes the biomarker assays used in this study. **ESF Table 2** provides the definitions and components of the biomarker composites.

**Table 1.** Principal component analyses for the Connor–Davidson Resilience Scale (CD-RISC) items.

| **Item** | **Loading** | **Item** | **Loading** | **Item** | **Loading** |
|---|---|---|---|---|---|
| RISC01 | 0.679 | RISC11 | 0.840 | RISC18 | 0.830 |
| RISC04 | 0.818 | RISC12 | 0.843 | RISC19 | 0.814 |
| RISC05 | 0.857 | RISC13 | 0.717 | RISC21 | 0.671 |
| RISC06 | 0.753 | RISC14 | 0.864 | RISC22 | 0.817 |
| RISC07 | 0.821 | RISC15 | 0.770 | RISC23 | 0.788 |
| RISC08 | 0.796 | RISC16 | 0.824 | RISC24 | 0.725 |
| RISC10 | 0.749 | RISC17 | 0.863 | RISC25 | 0.735 |
| KMO = 0.947<br>χ<sup>2</sup> = 1957.924<br>df = 210, p < 0.001<br>VE = 62.600% |  |  |  |  |  |

Loadings are for the principal component of the 21 retained items. Items 2, 3, 9, and 20 were excluded because their initial component loadings were below 0.60. KMO, Kaiser–Meyer–Olkin measure of sampling adequacy; χ<sup>2</sup> , chi-square statistic for Bartlett’s test of sphericity; df, degrees of freedom; VE, variance explained.

### Statistical Analysis

Statistical analyses were performed using IBM SPSS Statistics 30 for Windows, R, and SmartPLS 4. All tests were two-tailed with α =0.05. Data distributions were inspected prior to analysis, and variables were transformed as needed (log10, square root, rank-based, or winsorized transformations). Missing values were imputed using the k-nearest neighbors (KNN) method.

Principal component analysis (PCA) was performed on the CD-RISC items to derive a psychological resilience score (PC-CD-RISC). The criteria were a Kaiser – Meyer – Olkin (KMO) value > 0.70, a significant Bartlett’s test of sphericity (P < 0.05), > 50% of the total variance explained by the first component, and loadings > 0.60 on this component for all retained items.

Continuous variables were compared between patients with MDD and healthy controls using analysis of variance or covariate-adjusted general linear models, as appropriate. Categorical variables were compared using Pearson’s χ² test or Fisher’s exact test, as appropriate. Pearson correlations were used to assess pairwise associations between continuous variables. Point-biserial correlations were used to assess associations between continuous and binary variables. The Benjamini–Hochberg procedure was used to control the false discovery rate (FDR), with q < 0.05 considered statistically significant.

Candidate biomarkers were screened for their association with PC-CD-RISC using Boruta, elastic-net regression, and sparse partial least squares (sPLS) regression. Boruta support required a confirmed decision. For elastic net and sPLS, support required a selection frequency of at least 60% across 200 repeated subsamples and a screening rank within the top 15. Biomarkers supported by at least two of the three methods were retained.

Partial least squares (PLS) regression was used to predict PC-CD-RISC. Predictive performance was assessed using nested five-fold cross-validation with 100 outer repetitions and summarized by cross-validated R², root mean squared error (RMSE), and mean absolute error (MAE). Predictor importance was assessed using variable importance in projection (VIP) scores.

Multiple linear regression analyses followed a systems-biology-informed explanatory approach. We examined associations of adverse childhood experiences (ACEs) and biomarkers with psychological resilience. In models of clinical phenotypes, psychological resilience was also included as a candidate explanatory variable. Candidate predictors were screened using stepwise regression (entry P = 0.05, removal P = 0.10). Ridge regression was used to assess the consistency of coefficient directions, and best-subset regression was used to compare predictor combinations using the Akaike information criterion (AIC) and Bayesian information criterion (BIC). Final model selection took into account statistical performance, parsimony, collinearity, and consistency with established systems-biology knowledge. The selected predictors were then entered simultaneously into each final model to estimate their mutually adjusted associations with the outcome.

Model robustness was assessed using 1,000 bootstrap resamples. Multicollinearity was examined using tolerance and variance inflation factors (VIFs). We reported standardized regression coefficients (β), t statistics, two-sided P values (α = 0.05), model R², and F statistics with their degrees of freedom. Model performance was evaluated using five-fold cross-validation repeated 1,000 times and summarized by mean cross-validated R², RMSE, and MAE.

Partial least squares structural equation modeling (PLS-SEM) was performed in SmartPLS 4 to examine direct and indirect associations among ACEs, biomarkers, psychological resilience (PC-CD-RISC), and clinical phenotypes. Path coefficients and specific indirect effects were evaluated using 5,000 bootstrap resamples with bias-corrected and accelerated confidence intervals and two-tailed tests. Model evaluation included the standardized root mean square residual (SRMR), R² values for endogenous variables, and inner model VIFs. Predictive performance was assessed using PLSpredict (Q²predict) and the cross-validated predictive ability test (CVPAT).

The sample size required for the primary analysis was calculated using G*Power version 3.1.9.4 for a fixed-model multiple linear regression testing whether R² differed from zero, with PC-CD-RISC as the outcome. Assuming that the model would explain 15% of the variance in PC-CD-RISC (R² = 0.15, f² = 0.176), with an α level of 0.05, 80% power, and a maximum of seven predictors, the minimum required sample size was 89 participants. The final regression sample comprised 103 participants, exceeding this requirement and supporting the adequacy of the multivariable regression analyses. Post hoc power was also calculated for the final regression models using their observed R² values and model-specific sample sizes.

## Results

### Principal component analysis of the CD-RISC items

In the initial PCA of the 25 CD-RISC items, the first component explained 54.85% of the total variance. Items 2, 3, 9, and 20 were excluded because their loadings (0.532, 0.365, 0.336, and 0.286, respectively) were below 0.60. In the final analysis of the 21 retained items, the component explained 62.60% of the total variance, with item loadings ranging from 0.671 to 0.864 (**Table 1**). The resulting component score was used as the measure of psychological resilience (PC-CD-RISC).

### Clinical characteristics and biomarkers in patients with MDD and HCs

As shown in **Table 2**, patients with MDD had lower PC-CD-RISC scores than HCs. Patients with MDD had higher scores than HCs for neuroticism, affective and physiosomatic symptoms, OSOD, current SI, total SB, ROI, sexual abuse, Four ACEs, and Total ACEs. The groups did not differ significantly in age, sex, education, smoking status, BMI, or prevalence of metabolic syndrome. After FDR correction, patients with MDD had significantly higher values than HCs for API, EGF, OxHDL/OxLDL, DHA/EPA, CERLNAPE, LPS-TLR, Translocation, FPA, the proinflammatory dysbiosis module, and the BSCFA index. Corresponding comparisons showed significantly lower values for ApoA1, RCT, Total ANTIOX, HDL/OxHDL, GAP, PUFA remodeling, even-chain SFA, VLCFA, CARSM, and LYSOLPE, as well as lower concentrations of acetic, propionic, and butanoic acids. The groups did not differ significantly in sCD40L, IRS, CIRS, or AA/EPA.

**Table 2.**
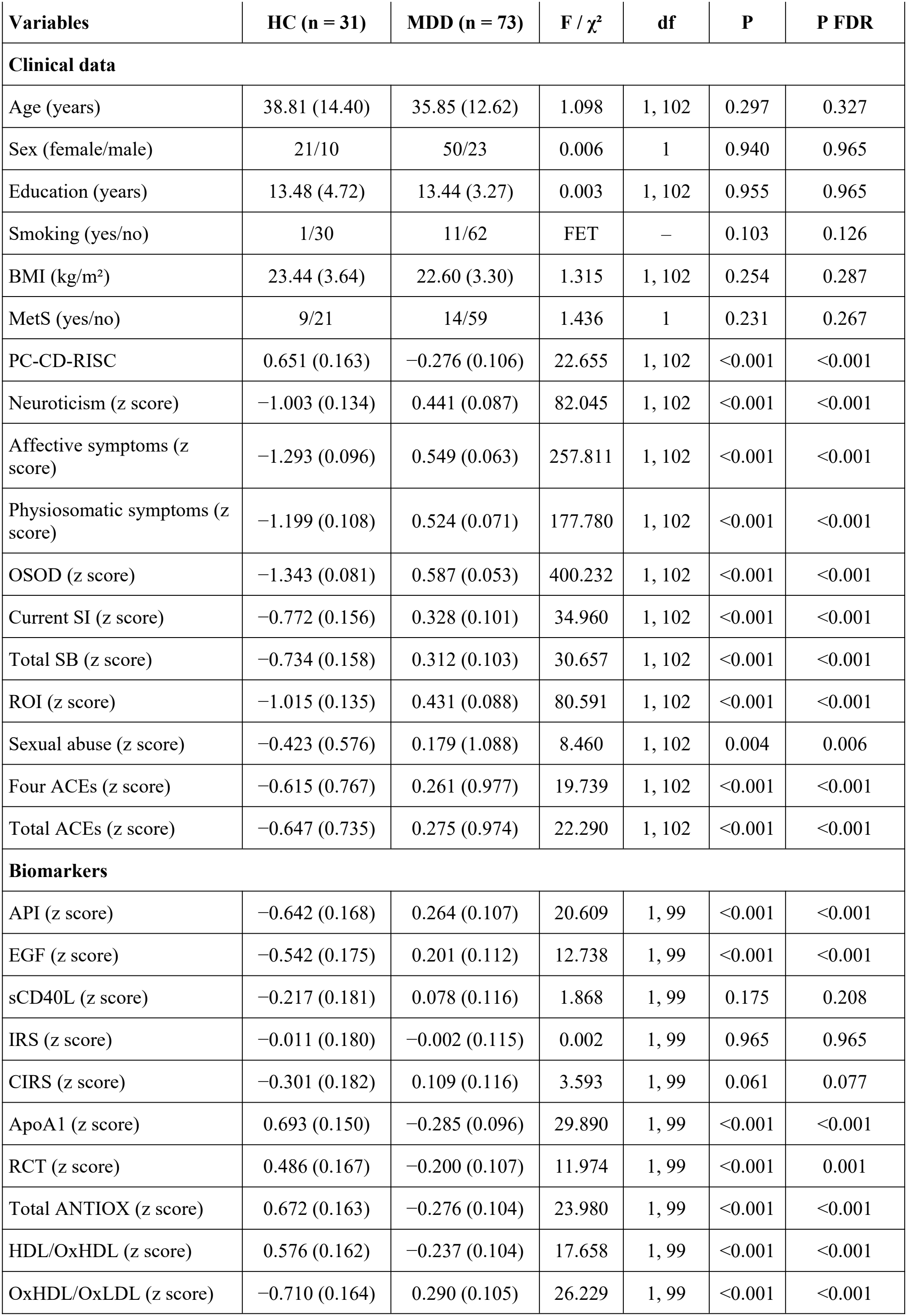
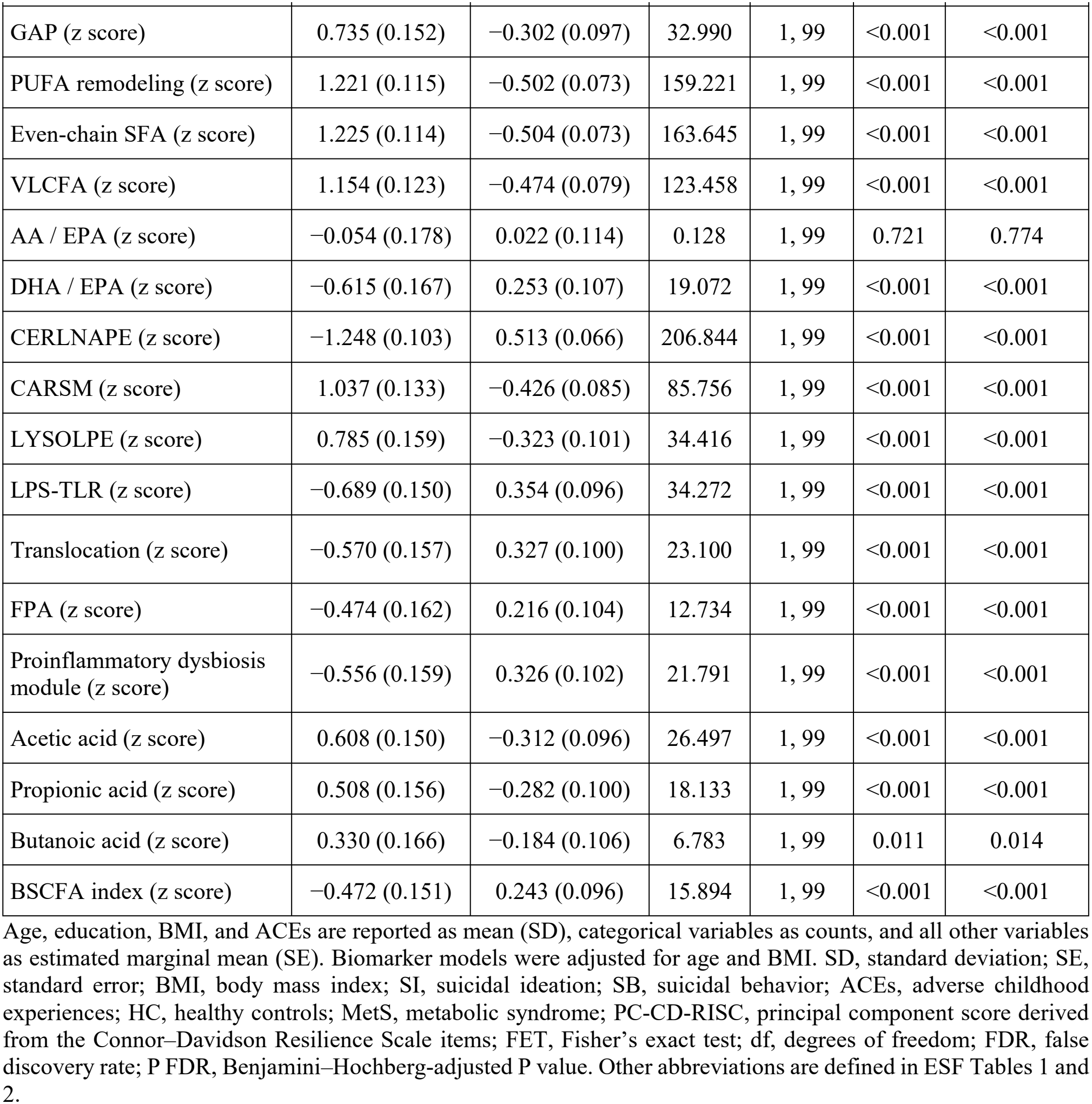
Clinical data and biomarkers in HC and MDD.

| **Variables** | **HC (n = 31)** | **MDD (n = 73)** | **F / χ<sup>2</sup>** | **df** | **P** | **P FDR** |
|---|---|---|---|---|---|---|
| **Clinical data** |  |  |  |  |  |  |
| Age (years) | 38.81 (14.40) | 35.85 (12.62) | 1.098 | 1, 102 | 0.297 | 0.327 |
| Sex (female/male) | 21/10 | 50/23 | 0.006 | 1 | 0.940 | 0.965 |
| Education (years) | 13.48 (4.72) | 13.44 (3.27) | 0.003 | 1, 102 | 0.955 | 0.965 |
| Smoking (yes/no) | 1/30 | 11/62 | FET | – | 0.103 | 0.126 |
| BMI (kg/m<sup>2</sup>) | 23.44 (3.64) | 22.60 (3.30) | 1.315 | 1, 102 | 0.254 | 0.287 |
| MetS (yes/no) | 9/21 | 14/59 | 1.436 | 1 | 0.231 | 0.267 |
| PC-CD-RISC | 0.651 (0.163) | −0.276 (0.106) | 22.655 | 1, 102 | <0.001 | <0.001 |
| Neuroticism (z score) | −1.003 (0.134) | 0.441 (0.087) | 82.045 | 1, 102 | <0.001 | <0.001 |
| Affective symptoms (z score) | −1.293 (0.096) | 0.549 (0.063) | 257.811 | 1, 102 | <0.001 | <0.001 |
| Physiosomatic symptoms (z score) | −1.199 (0.108) | 0.524 (0.071) | 177.780 | 1, 102 | <0.001 | <0.001 |
| OSOD (z score) | −1.343 (0.081) | 0.587 (0.053) | 400.232 | 1, 102 | <0.001 | <0.001 |
| Current SI (z score) | −0.772 (0.156) | 0.328 (0.101) | 34.960 | 1, 102 | <0.001 | <0.001 |
| Total SB (z score) | −0.734 (0.158) | 0.312 (0.103) | 30.657 | 1, 102 | <0.001 | <0.001 |
| ROI (z score) | −1.015 (0.135) | 0.431 (0.088) | 80.591 | 1, 102 | <0.001 | <0.001 |
| Sexual abuse (z score) | −0.423 (0.576) | 0.179 (1.088) | 8.460 | 1, 102 | 0.004 | 0.006 |
| Four ACEs (z score) | −0.615 (0.767) | 0.261 (0.977) | 19.739 | 1, 102 | <0.001 | <0.001 |
| Total ACEs (z score) | −0.647 (0.735) | 0.275 (0.974) | 22.290 | 1, 102 | <0.001 | <0.001 |
| **Biomarkers** |  |  |  |  |  |  |
| API (z score) | −0.642 (0.168) | 0.264 (0.107) | 20.609 | 1, 99 | <0.001 | <0.001 |
| EGF (z score) | −0.542 (0.175) | 0.201 (0.112) | 12.738 | 1, 99 | <0.001 | <0.001 |
| sCD40L (z score) | −0.217 (0.181) | 0.078 (0.116) | 1.868 | 1, 99 | 0.175 | 0.208 |
| IRS (z score) | −0.011 (0.180) | −0.002 (0.115) | 0.002 | 1, 99 | 0.965 | 0.965 |
| CIRS (z score) | −0.301 (0.182) | 0.109 (0.116) | 3.593 | 1, 99 | 0.061 | 0.077 |
| ApoA1 (z score) | 0.693 (0.150) | −0.285 (0.096) | 29.890 | 1, 99 | <0.001 | <0.001 |
| RCT (z score) | 0.486 (0.167) | −0.200 (0.107) | 11.974 | 1, 99 | <0.001 | 0.001 |
| Total ANTIOX (z score) | 0.672 (0.163) | −0.276 (0.104) | 23.980 | 1, 99 | <0.001 | <0.001 |
| HDL/OxHDL (z score) | 0.576 (0.162) | −0.237 (0.104) | 17.658 | 1, 99 | <0.001 | <0.001 |
| OxHDL/OxLDL (z score) | −0.710 (0.164) | 0.290 (0.105) | 26.229 | 1, 99 | <0.001 | <0.001 |
| GAP (z score) | 0.735 (0.152) | −0.302 (0.097) | 32.990 | 1, 99 | <0.001 | <0.001 |
| PUFA remodeling (z score) | 1.221 (0.115) | −0.502 (0.073) | 159.221 | 1, 99 | <0.001 | <0.001 |
| Even-chain SFA (z score) | 1.225 (0.114) | −0.504 (0.073) | 163.645 | 1, 99 | <0.001 | <0.001 |
| VLCFA (z score) | 1.154 (0.123) | −0.474 (0.079) | 123.458 | 1, 99 | <0.001 | <0.001 |
| AA / EPA (z score) | −0.054 (0.178) | 0.022 (0.114) | 0.128 | 1, 99 | 0.721 | 0.774 |
| DHA / EPA (z score) | −0.615 (0.167) | 0.253 (0.107) | 19.072 | 1, 99 | <0.001 | <0.001 |
| CERLNAPE (z score) | −1.248 (0.103) | 0.513 (0.066) | 206.844 | 1, 99 | <0.001 | <0.001 |
| CARSM (z score) | 1.037 (0.133) | −0.426 (0.085) | 85.756 | 1, 99 | <0.001 | <0.001 |
| LYSOLPE (z score) | 0.785 (0.159) | −0.323 (0.101) | 34.416 | 1, 99 | <0.001 | <0.001 |
| LPS-TLR (z score) | −0.689 (0.150) | 0.354 (0.096) | 34.272 | 1, 99 | <0.001 | <0.001 |
| Translocation (z score) | −0.570 (0.157) | 0.327 (0.100) | 23.100 | 1, 99 | <0.001 | <0.001 |
| FPA (z score) | −0.474 (0.162) | 0.216 (0.104) | 12.734 | 1, 99 | <0.001 | <0.001 |
| Proinflammatory dysbiosis module (z score) | −0.556 (0.159) | 0.326 (0.102) | 21.791 | 1, 99 | <0.001 | <0.001 |
| Acetic acid (z score) | 0.608 (0.150) | −0.312 (0.096) | 26.497 | 1, 99 | <0.001 | <0.001 |
| Propionic acid (z score) | 0.508 (0.156) | −0.282 (0.100) | 18.133 | 1, 99 | <0.001 | <0.001 |
| Butanoic acid (z score) | 0.330 (0.166) | −0.184 (0.106) | 6.783 | 1, 99 | 0.011 | 0.014 |
| BSCFA index (z score) | −0.472 (0.151) | 0.243 (0.096) | 15.894 | 1, 99 | <0.001 | <0.001 |

Age, education, BMI, and ACEs are reported as mean (SD), categorical variables as counts, and all other variables as estimated marginal mean (SE). Biomarker models were adjusted for age and BMI. SD, standard deviation; SE, standard error; BMI, body mass index; SI, suicidal ideation; SB, suicidal behavior; ACEs, adverse childhood experiences; HC, healthy controls; MetS, metabolic syndrome; PC-CD-RISC, principal component score derived from the Connor–Davidson Resilience Scale items; FET, Fisher’s exact test; df, degrees of freedom; FDR, false discovery rate; P FDR, Benjamini–Hochberg-adjusted P value. Other abbreviations are defined in ESF Tables 1 and 2.

### Biomarker selection and PLS regression for PC-CD-RISC

The candidate biomarkers were screened for their association with PC-CD-RISC using Boruta (**Figure 1A**), elastic-net regression (**Figure 1B**), and sPLS regression (**Figure 1C**). Ten biomarkers were supported by at least two methods (**Figure 1D**). All three methods supported Translocation, CERLNAPE, propionic acid, CARSM, and GAP. Of the remaining five, LPS-TLR, EGF, acetic acid, and API were supported by elastic net and sPLS, whereas OxHDL/OxLDL was supported by Boruta and sPLS.

**Figure 1.**
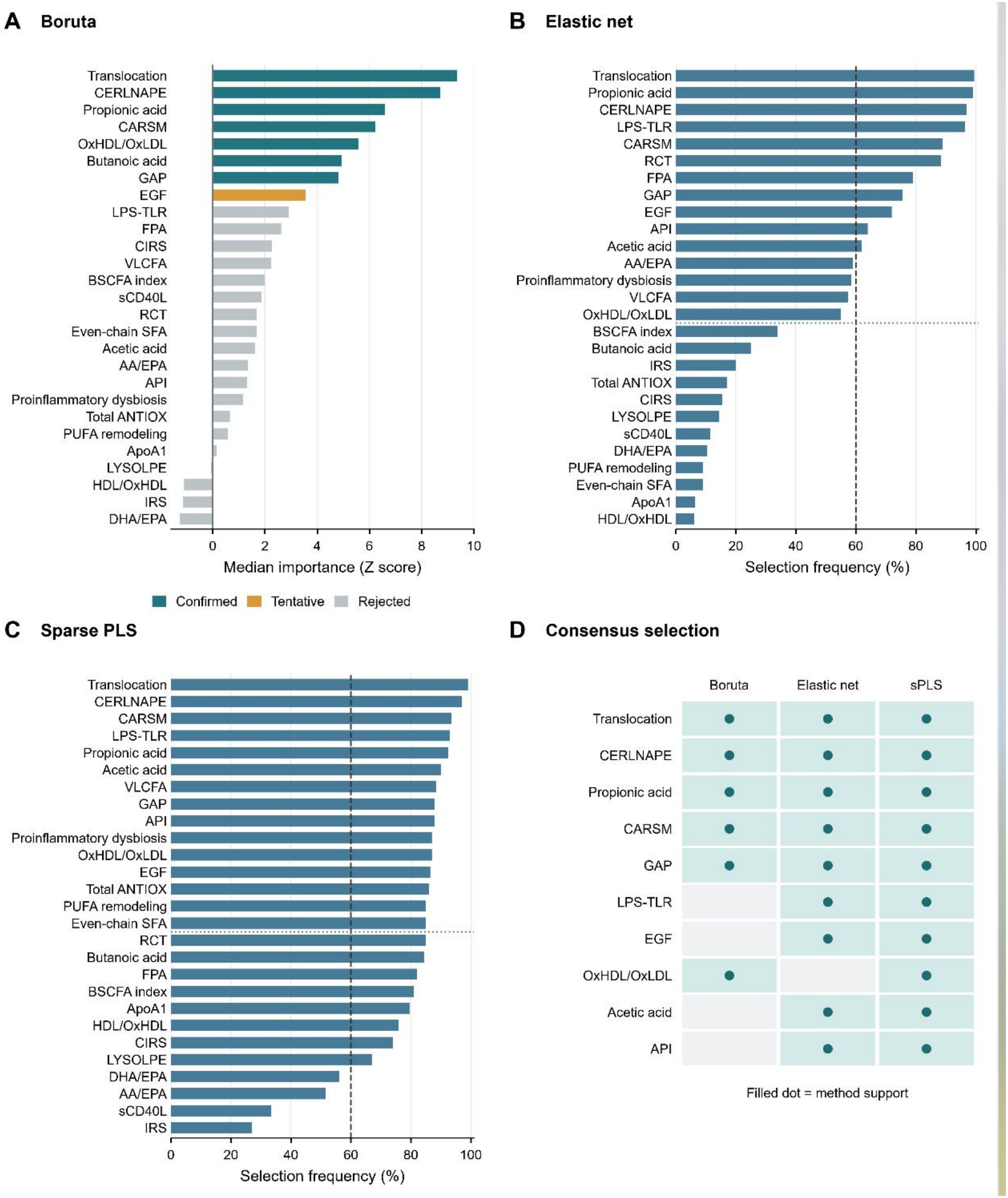
Biomarker selection for PC-CD-RISC. (A) Median Boruta importance for the candidate biomarkers, colored by selection decision. (B, C) Selection frequencies across 200 subsamples for elastic-net and sparse partial least squares (sPLS) regression, respectively. Biomarkers are ordered by screening rank. The vertical dashed line marks the 60% frequency threshold, and the horizontal dotted line separates the top 15 biomarkers from the remaining candidates. (D) Method support for the 10 retained biomarkers. A filled dot indicates a confirmed Boruta decision or, for elastic net and sPLS, a selection frequency ≥60% and a rank within the top 15. Biomarkers supported by at least two methods were retained.

The 10 selected biomarkers were entered into a PLS regression model with Four ACEs, sexual abuse, and age. Compared with the full 30-predictor model, this model had higher R²Y (0.306 vs. 0.260) and internal Q² (0.255 vs. 0.188). In 100 repetitions of nested five-fold cross-validation, it also had higher mean R² (0.242 vs. 0.160) and lower mean RMSE (0.866 vs. 0.911) and MAE (0.652 vs. 0.684). Five predictors had VIP scores above 1: Four ACEs, CERLNAPE, Translocation, CARSM, and LPS-TLR (**ESF Figure 1**).

### Correlations of PC-CD-RISC with biomarkers, ACEs, and clinical characteristics

Across all participants, PC-CD-RISC was positively correlated with CARSM, acetic acid, propionic acid, and GAP and negatively correlated with CERLNAPE, Translocation, LPS-TLR, API, OxHDL/OxLDL, and EGF (**ESF Figure 2**). Higher sexual abuse, Four ACEs, and Total ACEs scores were also associated with lower PC-CD-RISC scores.

**Figure 2.**
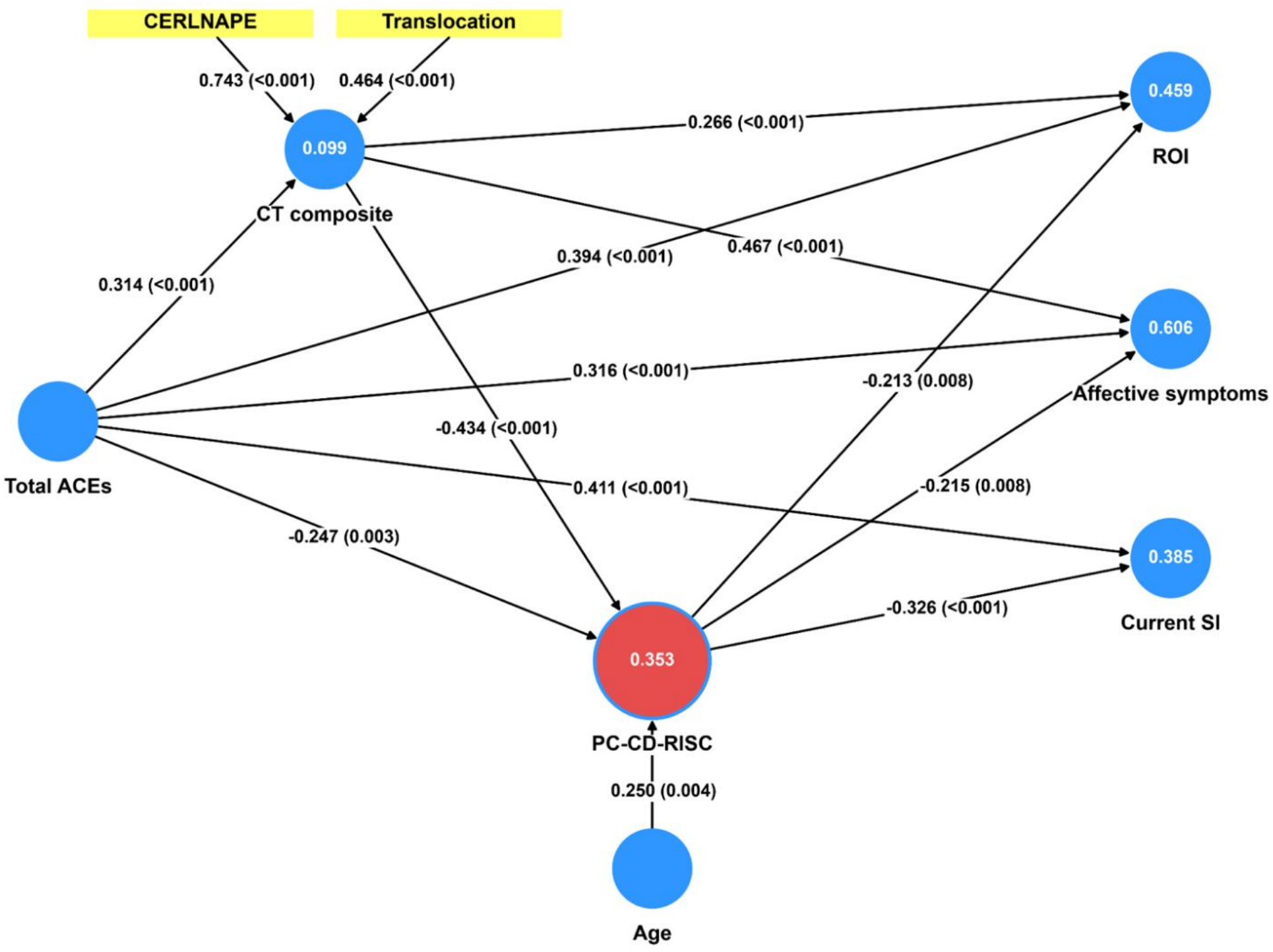
PLS-SEM of psychological resilience and clinical phenotypes. The CT composite comprises CERLNAPE and Translocation. Values on arrows from these two indicators to the composite are outer weights. Values on arrows between circles are standardized path coefficients, and parentheses indicate bootstrap P values. Values inside circles indicate the proportion of variance explained (R²) for each endogenous variable.

PC-CD-RISC was negatively correlated with neuroticism, affective and physiosomatic symptoms, OSOD, current SI, total SB, and ROI. Among these clinical phenotypes, affective symptoms showed the strongest inverse correlation with PC-CD-RISC. PC-CD-RISC was positively correlated with age, while its correlations with sex, MetS, and BMI were nonsignificant.

Among the 73 patients with MDD, 48 received antidepressants, 33 benzodiazepines, 8 mood stabilizers, and 22 antipsychotics. None of these medication classes showed a significant overall association with the PC-CD-RISC and selected biomarkers in multivariate analyses (all P > 0.05).

### Multiple linear regression analyses of PC-CD-RISC and clinical phenotypes

As shown in **Table 3**, CERLNAPE, Total ACEs, and Translocation (all negatively associated), together with age (positively associated), explained 35.3% of the variance in PC-CD-RISC (Model 1, mean CV-R² = 0.264). **ESF Figure 3A** shows the partial regression of PC-CD-RISC on CERLNAPE. In Model 2, Total ACEs and LPS-TLR (positively associated) and PC-CD-RISC (negatively associated) explained 50.9% of the variance in neuroticism. In Model 3, CERLNAPE, Total ACEs, and OxHDL/OxLDL (positively associated) and PC-CD-RISC and MetS (negatively associated) explained 64.1% of the variance in affective symptoms. **ESF Figure 3B** shows the partial regression of affective symptoms on PC-CD-RISC. In Model 4, Total ACEs and EGF (positively associated) and PC-CD-RISC (negatively associated) explained 41.9% of the variance in current SI. Higher Total ACEs, lower PC-CD-RISC, and lower CARSM were associated with higher total SB (Model 5, R² = 0.436) and ROI (Model 6, R² = 0.507), with higher OxHDL/OxLDL also associated with higher ROI. Mean CV-R² ranged from 0.365 to 0.592 across Models 2–6.

**Table 3.**
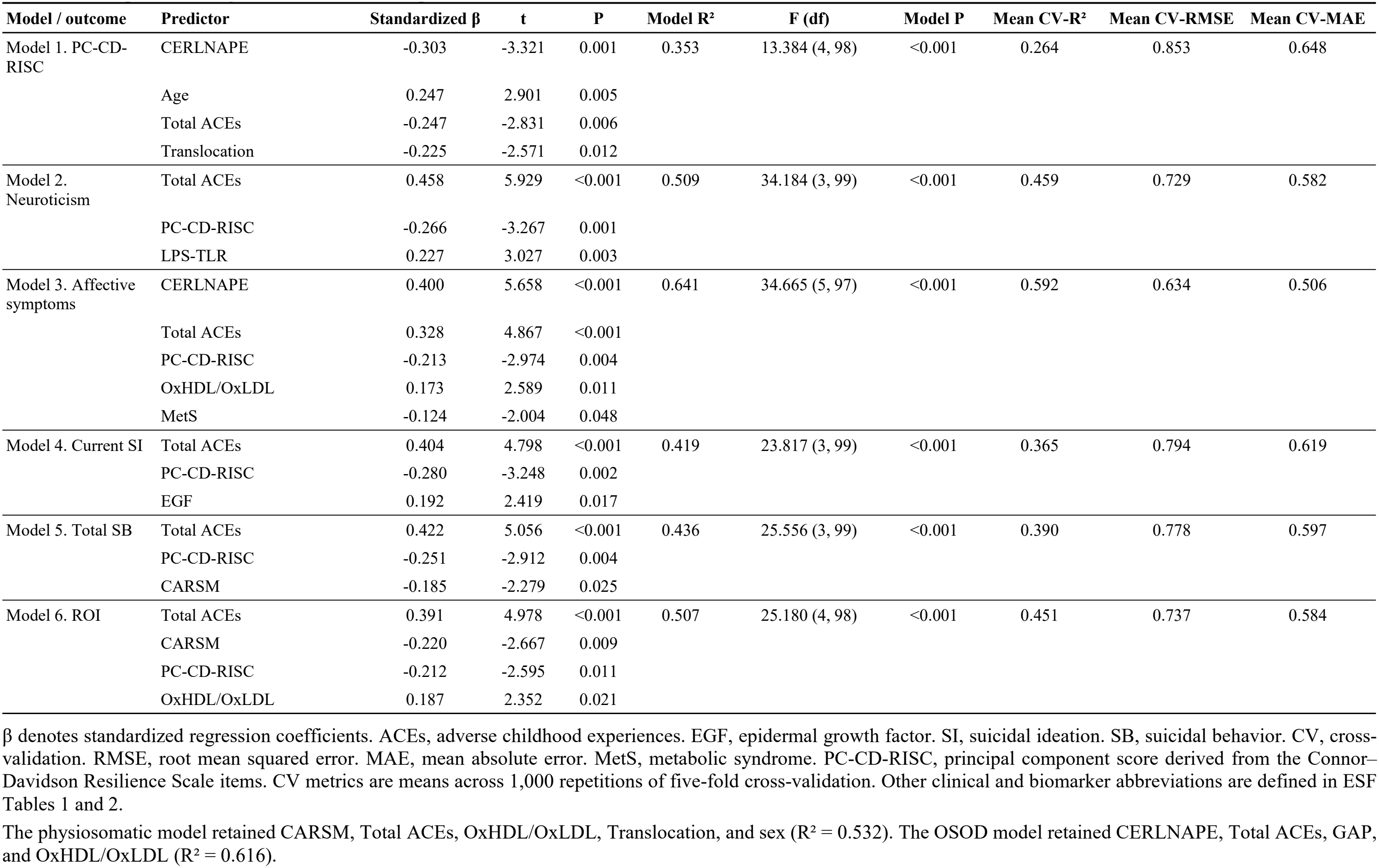
Multiple linear regression models and repeated cross-validation.

Total ACEs and biomarkers, together with sex in the physiosomatic symptom model, explained 53.2% of the variance in physiosomatic symptoms and 61.6% of the variance in OSOD. Neither model retained PC-CD-RISC. Post hoc statistical power exceeded 0.999 for all eight regression models.

### PLS-SEM of psychological resilience and clinical phenotypes

As shown in **Figure 2**, total ACEs, the CERLNAPE–Translocation (CT) composite, and age jointly explained 35.3% of the variance in PC-CD-RISC. The model explained 60.6% of the variance in affective symptoms, 38.5% in current SI, and 45.9% in ROI. The indirect effects supported a statistical mediating role for the CT composite in the association between Total ACEs and PC-CD-RISC, and for PC-CD-RISC in the associations of both Total ACEs and the CT composite with the three clinical outcomes.

Bootstrap analysis showed a significant indirect effect of Total ACEs on PC-CD-RISC through the CT composite (β = −0.136, t = 2.87, P = 0.004). Total ACEs showed significant specific indirect effects through PC-CD-RISC on affective symptoms (β = 0.053, t = 1.99, P = 0.047), current SI (β = 0.080, t = 2.57, P = 0.010), and ROI (β = 0.053, t = 2.10, P = 0.036). The corresponding indirect effects of the CT composite through PC-CD-RISC were also significant for affective symptoms (β = 0.093, t = 2.09, P = 0.037), current SI (β = 0.141, t = 2.64, P = 0.008), and ROI (β = 0.093, t = 1.99, P = 0.047). Total ACEs also showed a significant serial indirect effect on current SI through the CT composite and PC-CD-RISC (β = 0.044, t = 2.22, P = 0.027). Age showed a negative indirect effect on current SI through PC-CD-RISC (β = −0.081, t = 2.10, P = 0.036).

Inner model VIFs ranged from 1.000 to 1.417, and the SRMR of the estimated model was 0.123. PLSpredict yielded positive Q²predict values for all endogenous variables. CVPAT showed that the overall model outperformed the indicator-average benchmark (P < 0.001).

## Discussion

The first major finding of this study is that psychological resilience involves multiple aberrations in immune and metabolic pathways. Early studies by Maes and colleagues demonstrated that psychological stress induces immune-inflammatory alterations, including increased production of pro-inflammatory cytokines and changes in leukocyte subset distribution (40–42). We extend this perspective by showing that psychological resilience may represent a clinically relevant dimension of stress-related adaptation associated with peripheral lipid remodeling and microbial dysbiosis. Rather than viewing resilience exclusively as a psychosocial attribute, our findings support its investigation within a broader developmental and systems-biological framework.

In the present study, patients with MDD showed significantly lower psychological resilience than healthy controls, and resilience was consistently and negatively associated with neuroticism, affective symptoms, current suicidal ideation, total suicidal behavior, and recurrence of illness. After adjustment for ACEs and the relevant peripheral biomarkers in multivariable regression models, PC-CD-RISC remained significantly negatively associated with several clinical phenotypes, with the exception of the physiosomatic symptom model and the overall severity of depression model. Southwick et al. (43) emphasized that resilience emerges from interactions among developmental experiences, psychological regulation, social environments, and biological systems. Masten’s developmental model holds that resilience reflects the functioning of multiple adaptive systems rather than a single protective trait (43, 44). The differential pattern in our results is consistent with previous work (45, 46) : resilience may be more closely related to the affective and stress-response dimensions of depression than to generalized somatic symptom burden or overall illness severity. Greater resilience may be associated with more effective emotion regulation, cognitive flexibility and recovery from stress, processes that are closely tied to depressive psychopathology (24, 47). Nevertheless, the relationship between resilience and depression is likely bidirectional; previous studies (48, 49) suggest that persistent depressive symptoms can undermine self-efficacy, coping resources and the evaluations of one’s own resilience.

One of the most notable findings of this study was the inverse association between CERLNAPE and psychological resilience. CERLNAPE remained negatively associated with resilience after adjustment for age, total ACEs, and the translocation module, while also showing a positive independent association with affective symptom severity. These observations suggest that ceramide-related lipid remodeling may be associated not only with depressive symptom expression but also with individual differences in perceived stress-adaptive capacity. Recent lipidomic work from our group showed that ceramide-centered membrane lipid homeostasis is altered in MDD (50). Accumulating evidence has implicated the acid sphingomyelinase–ceramide axis in stress-related psychopathology. Preclinical studies show that antidepressants functionally inhibit sphingomyelinase and lower hippocampal ceramide concentrations, thereby exerting neurogenic and behavioral effects, whereas elevating hippocampal ceramide alone is sufficient to induce depressive-like behaviour (51, 52). Chronic psychosocial stress in mice likewise increases hepatic and circulating ASM activity, hepatic C16:0-ceramide, and inflammatory gene expression (53), and clinical lipidomic studies consistently report elevated plasma C16-C24:1 ceramides in MDD, associated with symptom burden and antidepressant exposure (54, 55). Ceramides have been further characterized as neurotoxic lipids (56), and sphingolipids and ceramides participate in membrane microdomain organisation, disruption of mitochondrial bioenergetics, inflammatory regulation, and cellular stress responses (57–59). Kalinichenko and colleagues further propose that sphingolipid balance is a biological correlate of stress resilience and emotional well-being (60). Together, these findings suggest that a higher CERLNAPE burden may indicate a peripheral immunometabolic stress state that co-varies with reduced psychological resilience. Future investigations combining longitudinal lipidomics, neuroimaging, cerebrospinal fluid measurements, and experimental models are needed to determine whether these peripheral alterations are linked to changes in central stress-regulatory networks.

The identification of microbial features among the principal correlates of psychological resilience further supports the relevance of host–microbial interactions to stress-related adaptation. In the multivariable regression model, a gut microbiome-derived module reflecting bacterial translocation remained independently associated with lower resilience, whereas another module reflecting increased LPS and TLR activation was independently associated with greater neuroticism scores. These findings suggest that microbial ecological alterations may be linked to individual differences in emotional vulnerability and stress adaptation.

Valles-Colomer et al. (61) identified associations between gut microbial characteristics, quality of life, and depression, supporting the relevance of microbial functional potential to human emotional health. Dysbiosis of the gut microbial community can perturb host immunological and metabolic homeostasis, potentially reshaping host emotion, cognition and behavior (62–65), thereby constituting one of the peripheral biological underpinnings of inter-individual differences in resilience (66). In this study, the independent association between translocation and lower psychological resilience, together with the association between the LPS–TLR pathway and higher neuroticism, collectively suggests that microbiota-derived immune activation may link the peripheral microbial ecology to stress adaptation. When the intestinal barrier is compromised (67) and translocation of microbial components increases (68–70), TLR-mediated innate immune and inflammatory signalling may amplify the host’s stress responsivity, manifesting as greater emotional vulnerability and lower psychological resilience (69). Microbial neuroactive products such as short-chain fatty acids can influence emotion-regulatory and stress-response circuits in the brain via immune, neuroendocrine and vagal afferent pathways (71, 72), and alterations in their biosynthetic potential are considered a key functional mediator of the microbiota’s association with quality of life and depression (61). On the other hand, the systemic low-grade inflammation and oxidative stress induced by microbial dysbiosis upregulate acid sphingomyelinase activity and elevate circulating ceramides (73, 74). Taken together, microbial translocation, immune–inflammatory activation, and sphingolipid/membrane lipid remodelling may jointly shape a stress-adaptation phenotype that forms part of a broader peripheral immunometabolic stress state accompanying reduced psychological resilience (66).

In PLS-SEM, higher Total ACEs scores showed a significant indirect association with lower psychological resilience through the CT composite. Total ACEs also showed significant indirect associations with affective symptoms, current suicidal ideation, and recurrence of illness through lower resilience. Prior research has shown that ACEs are associated with psychological vulnerability in adulthood (75), and that their consequences may extend to long-term alterations in stress-response physiology (76, 77). Our findings therefore support the hypothesis that ACEs during sensitive developmental windows may, through a process of biological embedding (78), exert a programming effect on stress-responsive neural networks (79), while concurrently producing long-lasting dysregulation across neural, endocrine, immune and metabolic physiology (78) jointly shaping adult psychological resilience and clinical phenotypes (78, 79).

Lower psychological resilience was associated with greater current suicidal ideation in multivariable regression. In PLS-SEM, both Total ACEs and the CT composite showed significant indirect associations with current suicidal ideation through resilience. Within the Integrated Motivational–Volitional (IMV) model of suicidal behavior (80), ACEs constitute a distal vulnerability, while psychological resilience may buffer the transition from entrapment to suicidal ideation. The CERLNAPE–Translocation composite may represent a peripheral biological correlate of this vulnerability. Consistent with prior evidence (81, 82), individuals with higher resilience may be better able to regulate negative affect, reappraise defeat/entrapment experiences, re-engage with goals and mobilise adaptive coping resources, thereby interrupting the transformation of stressful experiences into suicidal ideation and manifesting a lower burden of suicide-related symptoms.

### Limitations and strengths

The present study has several methodological strengths. First, it integrated multiple NIMETOX-related domains, including acute-phase inflammatory responses, oxidative and antioxidant profiles, lipoprotein function, lipidomic and fatty-acid remodeling, microbial ecological signatures, and SCFA concentrations. Second, the convergence of Boruta, elastic-net, and sPLS screening strengthened the identification of candidate resilience-related biomarkers. The reduced PLS model, incorporating 10 selected biomarkers together with childhood adversity measures and age, demonstrated better internal predictive performance than the full 30-predictor model. Specifically, the reduced model achieved a higher mean nested cross-validated R² (0.242 versus 0.160) and lower prediction errors, supporting the potential value of biologically informed dimensionality reduction. Third, medication sensitivity analyses did not identify significant overall associations between the assessed psychotropic medication classes and resilience or the selected biomarkers.

Nevertheless, several limitations remain. Although the sample exceeded the prespecified minimum size for the primary regression analysis, the sample recruited from a single center limits generalizability. In addition, although medication classes were not significantly associated with the selected variables in multivariate analyses, residual confounding related to medication dosage, treatment duration, illness chronicity, dietary patterns, and other lifestyle factors cannot be excluded. Finally, longitudinal studies with harmonized phenotyping and independent validation cohorts are needed to establish the reproducibility and potential clinical relevance of these findings.

## Conclusion

Collectively, these findings suggest that psychological resilience is embedded within a broader network of developmental adversity, ceramide-centered lipid remodeling, and microbial translocation. Resilience may capture a clinically relevant dimension of stress-related adaptation associated with affective burden, suicidality, and illness recurrence. Clinically, assessing resilience alongside childhood adversity may help characterize vulnerability to affective symptoms and suicidality in MDD. These findings also provide a rationale for investigating whether interventions targeting ceramide metabolism or host–microbial interactions could enhance psychological resilience in MDD.

## Data Availability

The database created during this investigation will be provided by the corresponding author (MM) upon a reasonable request once the authors have thoroughly used the dataset.

## Ethics approval

This study was approved by the Ethics Committee of Sichuan Provincial People’s Hospital (Ethics (Research) 2024-203), in compliance with the International Guidelines for Human Research Protection and the ethical principles outlined in the Declaration of Helsinki.

## Consent to participate

Before participating in this study, each subject provided written informed consent.

## Consent for publication

All authors have given their approval for this paper to be published.

## Authors’ contributions

Jia Li: data curation, writing - original draft. Mengqi Niu: data curation, formal analysis, visualization, writing - original draft. Yueyang Luo: data curation. Abbas F. Almulla, Yingqian Zhang: writing - review and editing. Min Wang: data curation, writing - original draft. Michael Maes: supervision, conceptualization, formal analysis, writing - review and editing.

---

**ESF Table 1.** Analytical methods used to assess peripheral biomarkers.

| **Biomarker domain / analyte** | **Analytical method and sample preparation** | **Equipment, software, and source** |
|---|---|---|
| EGF, sCD40L, and cytokines comprising IRS and CIRS | Serum analytes were quantified by multiplex bead-based immunoassay. Intra-assay CVs were <5% and inter-assay CVs were <11.2%. | Human XL Cytokine Fixed Panel (LKTM014B, R&D Systems), Luminex 200 [1]. |
| Untargeted lipidomics | Serum lipids were extracted with cold methyl tert-butyl ether and methanol and analyzed by UPLC–HRMS. Lipid module scores were derived by principal component analysis. | ACQUITY UPLC CSH C18 column with a TripleTOF 6600 mass spectrometer (AB SCIEX). Data processing used XCMS, CAMERA, and metaX [2]. |
| Fatty-acid profile | Plasma fatty acids were quantified by targeted liquid chromatography–tandem mass spectrometry. | ACQUITY UPLC (Waters) coupled to a 6500 QTRAP mass spectrometer (AB SCIEX) [3]. |
| 16S rRNA sequencing | Microbial DNA was extracted with the E.Z.N.A. Stool DNA Kit. The V4–V5 region of the bacterial 16S rRNA gene was amplified using primers 515F/907R and sequenced as paired-end 2 × 300-bp reads. Reads were filtered and assembled with Trimmomatic; OTUs were clustered at 97% similarity using UPARSE, chimeras were removed with UCHIME, and taxonomy was assigned using UCLUST against SILVA SSU138.1 at 80% confidence. Genus relative abundances were summarized as z-score composites. | Illumina amplicon sequencing; UPARSE, UCHIME, UCLUST, and SILVA SSU138.1 [4] |
| Monomeric C-reactive protein (mCRP) | ELISA (BioVendor, Brno, Czech Republic). Sensitivity was 0.63 ng/mL. Intra-assay and inter-assay CVs were <10% and <15%, respectively. | Microplate reader (Thermo Fisher, Sky-High) [5]. |
| Albumin | Bromocresol green method (Beijing Strong Biotechnologies, Inc.). Intra-assay and inter-assay CVs were 1.20% and 2.10%, respectively. | Fully automated biochemical analyzer (ADVIA 2400, Siemens Healthcare Diagnostics Inc.) [1]. |
| Transferrin | Immunoturbidimetric assay (DIAYS Diagnostic System (Shanghai) Co., Ltd.). Analytical sensitivity was 0.03 g/L. Intra-assay and inter-assay CVs were 1.96% and 0.67%, respectively. | Fully automated biochemical analyzer (ADVIA 2400, Siemens Healthcare Diagnostics Inc.) [1]. |
| Short-chain fatty acids (SCFAs) | Fecal samples were extracted with methanol and derivatized with 2-PA derivatization reagent. Targeted SCFAs were quantified by UPLC–MS/MS in multiple-reaction monitoring mode. | ACQUITY UPLC I-Class system coupled to a TQ-S triple-quadrupole mass spectrometer (Waters). Data acquisition and processing used MassLynx 4.1 [6]. |
| High-density lipoprotein cholesterol (HDL-C) | Measured using a direct selective-inhibition method and reported in mmol/L; intra-assay CV <4% and inter-assay CV <10%. | Beijing Strong Biotechnologies reagent on an ADVIA 2400 analyzer [5] |
| Oxidized HDL (OxHDL) | Quantified by ELISA and reported in ng/mL. Assay sensitivity was 0.938 ng/mL; intra-assay and inter-assay CVs were 5.12% and 5.22%, respectively. | FineTest EH4858 ELISA kit; Thermo Fisher SkyHigh microplate reader [5] |
| Oxidized LDL (OxLDL) | Quantified by ELISA and reported in pg/mL. Assay sensitivity was 37.5 pg/mL; intra-assay and inter-assay CVs were 6.62% and 7.04%, respectively. | Elabscience E-EL-H6021 ELISA kit; Thermo Fisher SkyHigh microplate reader [5] |
| TAOC | TAOC was quantified using a colorimetric assay kit. Assay sensitivity was 0.62 U/mL; intra-assay and inter-assay CVs were 4.8% and 5.6%, respectively. | Elabscience E-BC-K136-M kit (Wuhan, China); Thermo Fisher SkyHigh microplate reader [5] |
| PON1 (CMPAase) | Serum CMPAase activity was quantified by monitoring the hydrolysis of 4-(chloromethyl)phenyl acetate (CMPA; CAS No. 39720-27-9) at 280 nm in UV-transparent 96-well plates at 25 °C. Kinetic absorbance was recorded for 4 min (16 measurements at 15-s intervals). Activity was expressed in U/mL. | CMPA substrate (Merck, USA); Thermo Fisher SkyHigh microplate reader [5] |
| LCAT index | Calculated as (1 − FC/TC) × 100 from free cholesterol (FC) and total cholesterol (TC). FC and TC were measured using the cholesterol oxidase–phenol aminophenazone (CHOD-PAP) method. | FC assay: mlbio, China; TC reagent: Beijing Strong Biotechnologies; ADVIA 2400 automated biochemical analyzer [7] |
| ApoA1 | Measured by immunoturbidimetry; intra-assay and inter-assay CVs were <3% and <10%, respectively. | Beijing Strong Biotechnologies reagent on an ADVIA 2400 automated biochemical analyzer [5] |
| Ghrelin, adiponectin, and PAI-1 | Analyte concentrations were measured using multiplex magnetic bead-based immunoassays and calculated by five-parameter logistic curve fitting. Intra-assay CVs were <10%. | Luminex xMAP technology with the MILLIPLEX Human Metabolic Hormone Panel V3 for ghrelin and the MILLIPLEX Human Adipokine Magnetic Bead Panel 1 for adiponectin and PAI-1 [8]. |

Abbreviations. ApoA1, apolipoprotein A-I. CMPAase, 4-(chloromethyl)phenyl acetate hydrolase activity. CV, coefficient of variation. EGF, epidermal growth factor. HDL-C, high-density lipoprotein cholesterol. IRS, immune-inflammatory response system. CIRS, compensatory immunoregulatory system. LCAT, lecithin–cholesterol acyltransferase. OTU, operational taxonomic unit. OxHDL and OxLDL, oxidized high- and low-density lipoproteins. PAI-1, plasminogen activator inhibitor-1. PON1, paraoxonase 1. rRNA, ribosomal RNA. sCD40L, soluble CD40 ligand. TAOC, total antioxidant capacity. UPLC–HRMS, ultra-performance liquid chromatography–high-resolution mass spectrometry. UPLC–MS/MS, ultra-performance liquid chromatography–tandem mass spectrometry.

**ESF Table 2.** Definitions and construction of peripheral biomarkers and clinical phenotypes.

| **Domain** | **Label** | **Members/computation** | **Function / meaning** | **References** |
|---|---|---|---|---|
| Acute-phase response | API | zmCRP − zalbumin − ztransferrin | Balance of a positive acute-phase reactant against two negative acute-phase proteins; higher values indicate a stronger acute-phase inflammatory response. | Almulla et al., 2026 [5] |
| Immune profiles | IRS | M1 macrophage profile (IL-1α, IL-1β, TNF-α, and IL-6, excluding sIL-1RA), Th1 profile (IFN-α2, IFN-γ, IL-2, and IL-12p70), and Th17 profile (IL-6 and IL-17A). | Immune-inflammatory response system. | Niu et al. [1] |
| Immune profiles | CIRS | IL-4, IL-5, IL-10, and sIL-1RA. | Compensatory immunoregulatory system. | Niu et al. [1] |
| Lipoprotein / redox | RCT | zHDL-C + z(PON1 CMPAase activity) + zApoA1 + zLCAT | Reverse cholesterol transport and associated antioxidant functions; supports cholesterol efflux and return to the liver. | Chen et al., 2026 [7]; Almulla et al., 2023 [9] |
| Antioxidant defenses | Total ANTIOX | zAlbumin + zHDL-C + zApoA1 + zCMPAase + zTAOC | Combined circulating antioxidant defenses; lower values indicate reduced antioxidant capacity. | Almulla et al., 2026 [5] |
| Oxidized lipoproteins | HDL/OxHDL | zHDL-C − zOxHDL | HDL availability relative to its oxidized fraction; a lower score indicates greater HDL oxidation susceptibility. | Almulla et al., 2026 [5] |
| Oxidized lipoproteins | OxHDL/OxLDL | zOxHDL − zOxLDL | Relative predominance of HDL versus LDL oxidation; a higher score indicates more OxHDL relative to OxLDL on the standardized scale. | Almulla et al., 2026 [5] |
| Hormones and adipokines | GAP | zGhrelin + zAdiponectin + zPAI-1. | Combined ghrelin, adiponectin, and plasminogen activator inhibitor-1 score. | Chen et al. [8] |
| Fatty acids | PUFA remodeling | C16:2, C16:3, C16:4, C16:5, C17:2, C17:3, C18:4, C18:5, C19:2, C19:3, C19:4, C19:5, C20:2, C20:6, C21:2, C21:3, C21:4, C21:5, C22:2, C22:3, C22:7. | Highly unsaturated fatty-acid pool indexing elongation–desaturation and membrane remodeling; relevant to oxidative susceptibility and depletion of membrane PUFA diversity. | Maes et al., 2026 [3] |
| Fatty acids | Even-chain SFA | C14:0, C16:0, C18:0, C20:0, C22:0, C24:0, C26:0. | Even-chain saturated fatty-acid pool supplying membrane phospholipids and ceramide precursors; depletion is interpreted in the context of structural-lipid remodeling. | Maes et al., 2026 [3] |
| Fatty acids | VLCFA | C22:0, C22:1n-9, C22:2, C22:3, C22:4, C22:5n-6, C22:5n-3, C22:6n-3, C22:7, C23:0, C24:0, C24:1, C25:0, C26:0, C26:1. | Very-long-chain structural fatty acids involved in peroxisomal handling, and sphingolipid/myelin biology. | Maes et al., 2026 [3] |
| Fatty acids | AA/EPA | zC20:4n-6 − zC20:5n-3 | Relative abundance of the n-6 precursor AA versus the n-3 precursor EPA; reflects the balance of fatty-acid substrates for lipid mediators. | Maes et al., 2026 [3] |
| Fatty acids | DHA/EPA | zC22:6n-3 − zC20:5n-3 | Relative abundance of DHA versus EPA within the long-chain n-3 fatty-acid pool. | Maes et al., 2026 [3] |
| Lipidomics | CERLNAPE | 27 lipids, mainly ceramides, gangliosides, N-acyl lysophosphatidylethanolamines (LNAPE), and phosphatidylethanolamine (PE) species. | Ceramide-centered lipid module associated with lipotoxic signaling and membrane-lipid turnover; increased in the source MDD lipidomic study. | Zhang et al., 2026 [2] |
| Lipidomics | CARSM | Sphingomyelin 37:3;2O/7:0; CAR 22:0; CAR 10:0; 2-octenoylcarnitine; DL-acetylcarnitine; PE-NMe2(24:1(15Z)/18:2(9Z,12Z)). | Carnitine/sphingomyelin module related to mitochondrial fatty-acid handling and membrane homeostasis; lower scores indicate reduced bioenergetic support. | Zhang et al., 2026 [2] |
| Lipidomics | LYSOLPE | Lysophosphatidylcholine (LysoPC) (18:2/0:0); lysophosphatidylethanolamine (LysoPE) (P-18:0/0:0); lysophosphatidylethanolamine (LPE) 18:1; LPE O-20:1. | Lysophospholipid and ether-lysolipid module related to membrane turnover, repair, and antioxidant protection; depleted in the source MDD lipidomic study. | Zhang et al., 2026 [2] |
| Gut microbiome | LPS-TLR inflammatory load (LPS-TLR) | *Bacteroides + Parabacteroides + Sutterella + Odoribacter* | Gram-negative, proteolytic microbiota linked to gut barrier dysfunction and systemic immune activation. | Meng et al., 2026 [4] |
| Gut microbiome | Translocation | zFusobacterium + zPorphyromonas + zPhocea. | Oral pathobiont enrichment (OPE) associated with mucosal inflammation, impaired barrier function, and oral–gut microbial translocation. | Meng et al., 2026 [4] |
| Gut microbiome | FPA | zEggerthella + zSlackia − zAdlercreutzia. | Reflects a shift from protective polyphenol metabolism toward inflammatory host-metabolite transformation. | Meng et al., 2026 [4] |
| Gut microbiome | Proinflammatory dysbiosis module | Fusobacterium + Porphyromonas + Clostridioides + Eggerthella + Bacteroides | Pro-inflammatory microbial signature associated with endotoxin exposure and proteolytic metabolism. | Meng et al., 2026 [4] |
| Fecal SCFAs | BSCFA index | zIsovaleric acid + z(2-methylbutyric acid) − zIsobutyric acid. | Signed composite of branched-chain short-chain fatty acids. | Niu et al., 2026 [6] |
| Clinical phenotype | Affective symptoms | Principal component extracted from pure HAMD, pure HAMA, STAI-State, and pure BDI scores. | Affective symptom severity. | Niu et al. [1] |
| Clinical phenotype | Physiosomatic symptoms | Principal component extracted from the Somatic Symptom Scale–8 (SSS-8), pure chronic fatigue syndrome score, and pure physiosomatic score. | Physiosomatic symptom burden. | Niu et al. [1] |
| Clinical phenotype | OSOD | Principal component extracted from all clinical symptom domains except current suicidal ideation. | Overall severity of depression. | Niu et al. [1] |
| Clinical phenotype | Current SI | Principal component extracted from six Columbia–Suicide Severity Rating Scale items assessing the intensity and frequency of current suicidal ideation. | Current suicidal ideation. | Niu et al. [1] |
| Clinical phenotype | Total SB | z(lifetime suicidal behavior) + z(Current SI). Lifetime suicidal behavior combines z(lifetime suicide attempt frequency) and z(lifetime suicidal ideation). | Lifetime and current suicidal behavior. | Niu et al. [1] |
| Clinical phenotype | ROI | z(number of depressive episodes) + z(lifetime suicidal ideation frequency) + z(lifetime suicide attempt frequency). | Recurrence of illness. | Niu et al. [1] |

Note. z denotes a standardized score. AA, arachidonic acid. ANTIOX, antioxidant defenses. API, acute-phase inflammatory index. BDI, Beck Depression Inventory. BSCFA, branched-chain short-chain fatty acid. CAR, acylcarnitine. CARSM, carnitine/sphingomyelin module. CERLNAPE, ceramide-centered lipid module including N-acyl lysophosphatidylethanolamines. CIRS, compensatory immunoregulatory system. DHA, docosahexaenoic acid. EPA, eicosapentaenoic acid. FPA, functional polarization of Actinobacteria. GAP, ghrelin–adiponectin–PAI-1 composite. HAMA and HAMD, Hamilton Anxiety and Depression Rating Scales. IFN, interferon. IL, interleukin. IRS, immune-inflammatory response system. LPS–TLR, lipopolysaccharide–Toll-like receptor. LYSOLPE, lysophospholipid/ether-lysolipid module. MDD, major depressive disorder. OSOD, overall severity of depression. PUFA, polyunsaturated fatty acid. RCT, reverse cholesterol transport. ROI, recurrence of illness. SB, suicidal behavior. SFA, saturated fatty acid. SI, suicidal ideation. sIL-1RA, soluble interleukin-1 receptor antagonist. STAI-State, state subscale of the State–Trait Anxiety Inventory. Th, T helper. TNF, tumor necrosis factor. VLCFA, very-long-chain fatty acid. HDL-C, ApoA1, CMPAase, LCAT, PON1, PAI-1, and TAOC are defined in Table 1.

**ESF Figure 1.**
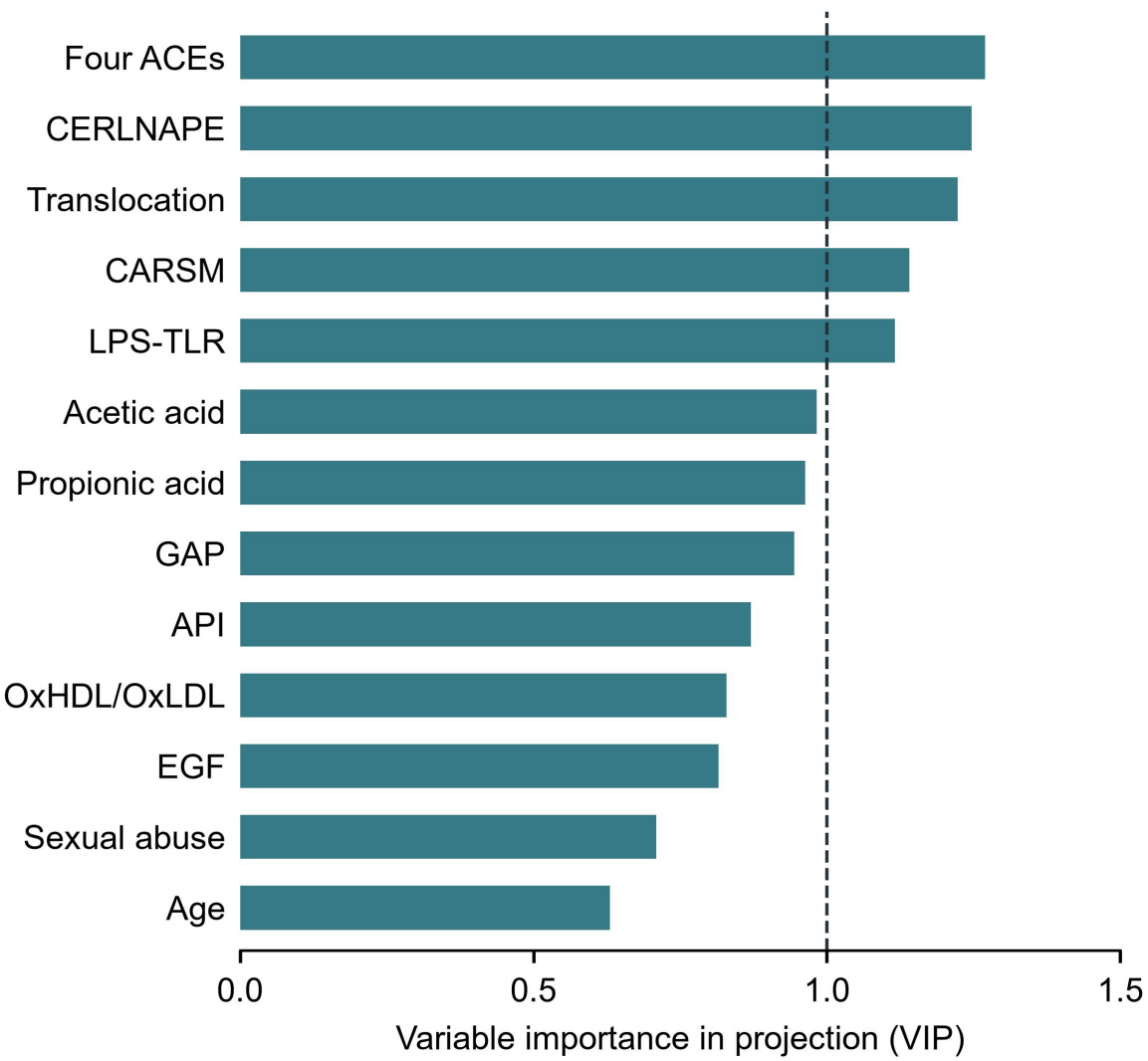
Variable importance in the PLS regression model for PC-CD-RISC. Bars show variable importance in projection (VIP) scores for the 13 predictors, ranked in descending order. The dashed line marks a VIP score of 1.

**ESF Figure 2.**
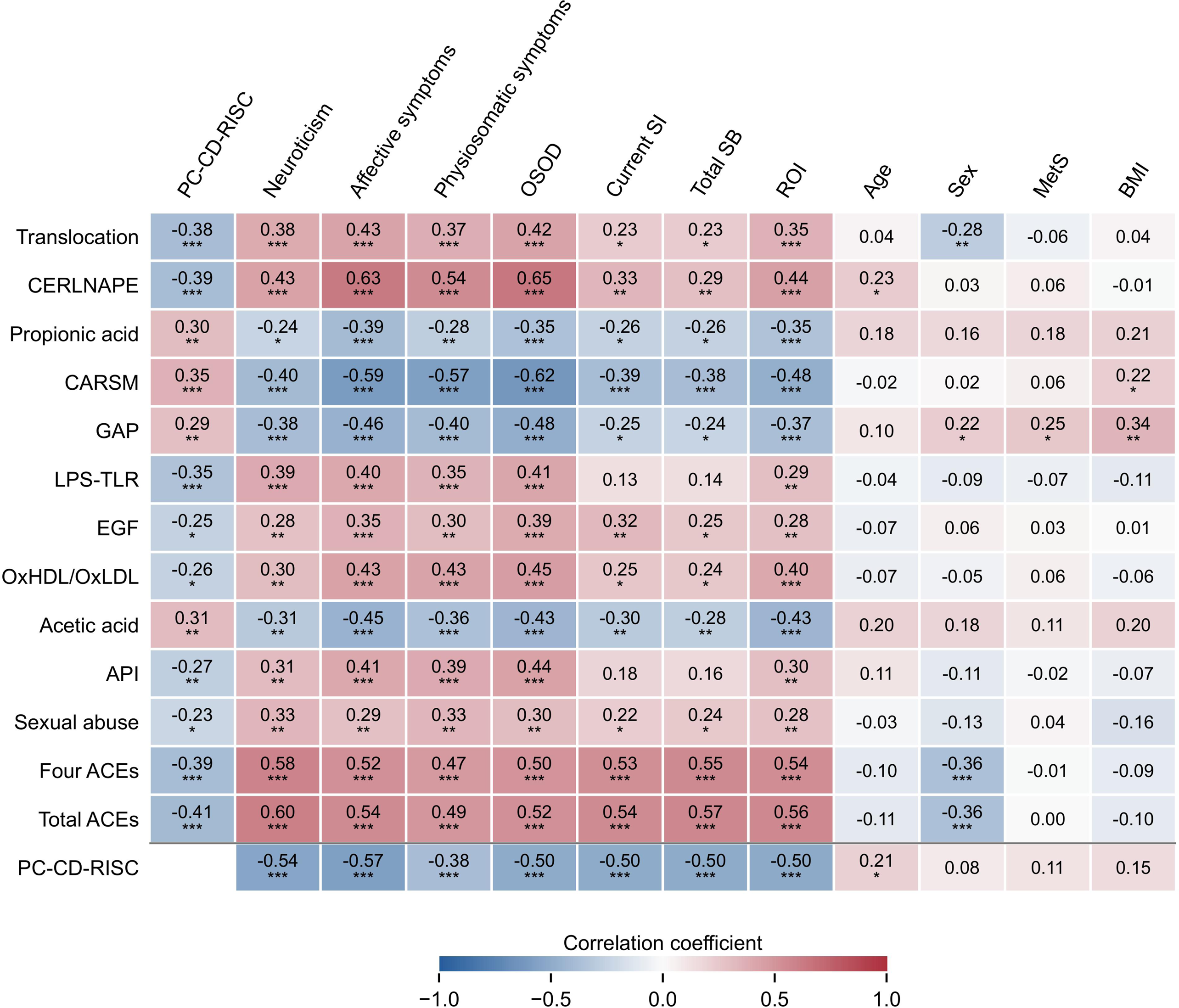
Correlations among PC-CD-RISC, selected biomarkers, adverse childhood experiences (ACEs), and clinical characteristics. Each cell shows the Pearson or point-biserial correlation coefficient for the full sample. The Benjamini–Hochberg procedure was used to adjust for multiple comparisons. One, two, and three asterisks indicate q < 0.05, q < 0.01, and q < 0.001, respectively.

**ESF Figure 3.**
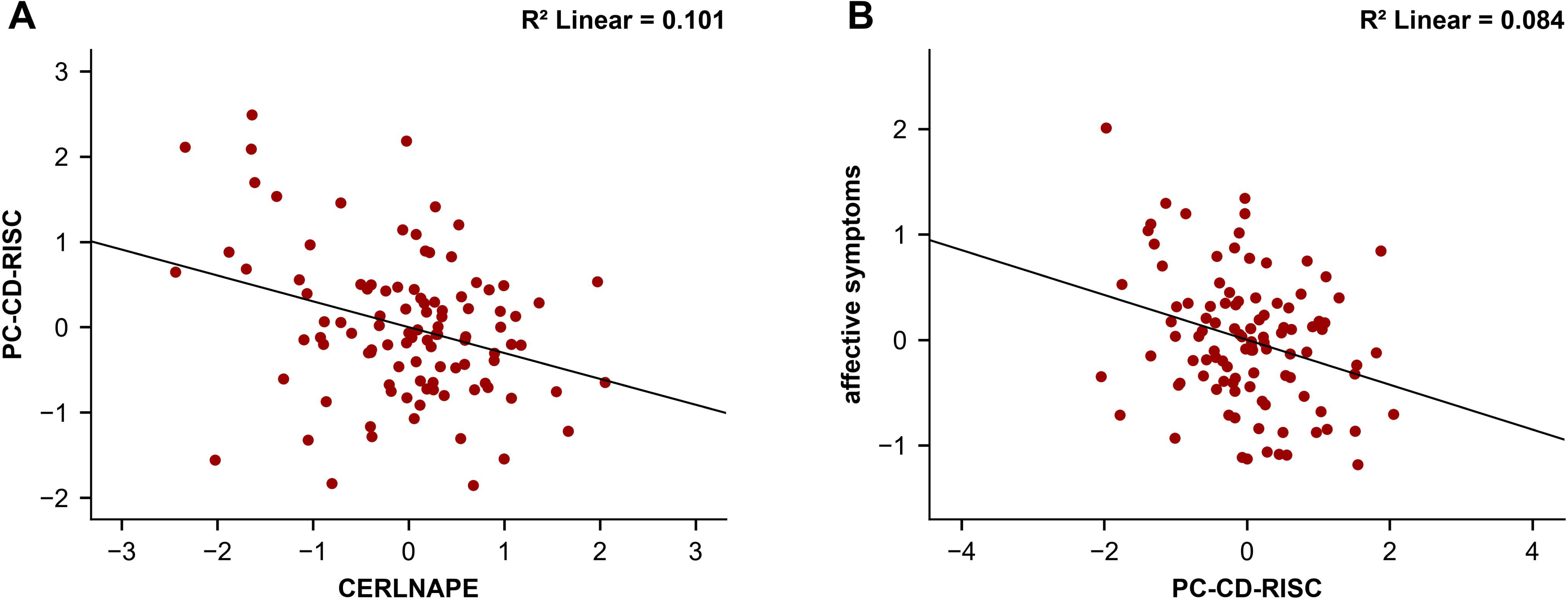
Partial regression plots. (A) Partial regression of PC-CD-RISC on CERLNAPE, adjusted for Total ACEs, Translocation, and age. (B) Partial regression of affective symptoms on PC-CD-RISC, adjusted for CERLNAPE, Total ACEs, OxHDL/OxLDL, and MetS.

## References

1. Malhi GS, Mann JJ. Depression. Lancet. 2018;392(10161):2299–312.

2. World Health Organization. Depressive disorder (depression) 2025 [cited 2026 Dec 2]. Available from: https://www.who.int/news-room/fact-sheets/detail/depression.

3. Luo Z, Zhu L, Shan S, Zhou J, Ying J, Jiang D, et al. Global, regional, and national burden of five major mental disorders in working-age population, 1990-2021: a systematic analysis for the Global Burden of Disease Study 2021. J Affect Disord. 2026;403:121243.

4. Maes M, Almulla AF, You Z, Zhang Y. Neuroimmune, metabolic and oxidative stress pathways in major depressive disorder. Nat Rev Neurol. 2025;21(9):473–89.

5. Maes M, Ruckoanich P, Chang YS, Mahanonda N, Berk M. Multiple aberrations in shared inflammatory and oxidative & nitrosative stress (IO&NS) pathways explain the co-association of depression and cardiovascular disorder (CVD), and the increased risk for CVD and due mortality in depressed patients. Prog Neuropsychopharmacol Biol Psychiatry. 2011;35(3):769–83.

6. Cai H, Xie XM, Zhang Q, Cui X, Lin JX, Sim K, et al. Prevalence of Suicidality in Major Depressive Disorder: A Systematic Review and Meta-Analysis of Comparative Studies. Front Psychiatry. 2021;12:690130.

7. Campbell D, Green MJ, Davies N, Demou E, Howe LD, Harrison S, et al. Effects of depression on employment and social outcomes: a Mendelian randomisation study. J Epidemiol Community Health. 2022;76(6):563–71.

8. Strawbridge R, Young AH, Cleare AJ. Biomarkers for depression: recent insights, current challenges and future prospects. Neuropsychiatr Dis Treat. 2017;13:1245–62.

9. Köhler CA, Freitas TH, Stubbs B, Maes M, Solmi M, Veronese N, et al. Peripheral Alterations in Cytokine and Chemokine Levels After Antidepressant Drug Treatment for Major Depressive Disorder: Systematic Review and Meta-Analysis. Mol Neurobiol. 2018;55(5):4195–206.

10. Maj M, Stein DJ, Parker G, Zimmerman M, Fava GA, De Hert M, et al. The clinical characterization of the adult patient with depression aimed at personalization of management. World Psychiatry. 2020;19(3):269–93.

11. Anda RF, Felitti VJ, Bremner JD, Walker JD, Whitfield C, Perry BD, et al. The enduring effects of abuse and related adverse experiences in childhood. A convergence of evidence from neurobiology and epidemiology. Eur Arch Psychiatry Clin Neurosci. 2006;256(3):174–86.

12. Arpawong TE, Mekli K, Lee J, Phillips DF, Gatz M, Prescott CA. A longitudinal study shows stress proliferation effects from early childhood adversity and recent stress on risk for depressive symptoms among older adults. Aging Ment Health. 2022;26(4):870–80.

13. Braithwaite EC, O’Connor RM, Degli-Esposti M, Luke N, Bowes L. Modifiable predictors of depression following childhood maltreatment: a systematic review and meta-analysis. Transl Psychiatry. 2017;7(7):e1162.

14. Zhao Y, Han L, Teopiz KM, McIntyre RS, Ma R, Cao B. The psychological factors mediating/moderating the association between childhood adversity and depression: A systematic review. Neurosci Biobehav Rev. 2022;137:104663.

15. Sisto A, Vicinanza F, Campanozzi LL, Ricci G, Tartaglini D, Tambone V. Towards a Transversal Definition of Psychological Resilience: A Literature Review. Medicina (Kaunas). 2019;55(11):745.

16. Connor KM, Davidson JRT. Development of a new resilience scale: the Connor-Davidson Resilience Scale (CD-RISC). Depress Anxiety. 2003;18(2):76–82.

17. Song S, Yang X, Yang H, Zhou P, Ma H, Teng C, et al. Psychological Resilience as a Protective Factor for Depression and Anxiety Among the Public During the Outbreak of COVID-19. Front Psychol. 2020;11:618509.

18. Xue X, Wang R, Xie Y, Wu H, Ling Y, Mei Y, et al. Network analysis of anxiety, depression, stress symptoms and psychological resilience in shift nurses. BMC Psychol. 2026;14(1):690.

19. Zhu Z, Yan Y, Chen D, Shi Y, Huang C, Li H, et al. Depression severity and neuropsychiatric symptoms among nursing home residents with late-life depression: a moderated mediation model of sleep quality and resilience. BMC Psychiatry. 2025;25(1):1162.

20. Wang J, Wang T, Cheng Y. Resilience as a moderator of the relationship between stress and different symptom dimensions of depression in adolescents with a history of childhood maltreatment: A multi-wave longitudinal study. Child Abuse Negl. 2024;154:106888.

21. Zheng K, Chu J, Zhang X, Ding Z, Song Q, Liu Z, et al. Psychological resilience and daily stress mediate the effect of childhood trauma on depression. Child Abuse Negl. 2022;125:105485.

22. Guo X, Tang G, Lin F, Fang H, Chen J, Zou T. Biological links between psychological factors and adolescent depression: childhood trauma, rumination, and resilience. BMC Psychiatry. 2024;24(1):907.

23. Yang R, Chen X, Tan G, Yang J, Du J, Li J, et al. Metabolic profiling in major depressive disorder with high psychological resilience: changes in amino acid and carbohydrate metabolism. BMC Psychiatry. 2026;26(1):151.

24. Fischer AS, Hagan KE, Gotlib IH. Functional neuroimaging biomarkers of resilience in major depressive disorder. Curr Opin Psychiatry. 2021;34(1):22–8.

25. Aizpurua-Perez I, Arregi A, Labaka A, Martinez-Villar A, Perez-Tejada J. Psychological resilience and cortisol levels in adults: A systematic review. Am J Hum Biol. 2023;35(12):e23954.

26. Beauchaine TP, Bell Z, Knapton E, McDonough-Caplan H, Shader T, Zisner A. Respiratory sinus arrhythmia reactivity across empirically based structural dimensions of psychopathology: A meta-analysis. Psychophysiology. 2019;56(5):e13329.

27. Cathomas F, Murrough JW, Nestler EJ, Han MH, Russo SJ. Neurobiology of Resilience: Interface Between Mind and Body. Biol Psychiatry. 2019;86(6):410–20.

28. Maes M. Precision Nomothetic Medicine in Depression Research: A New Depression Model, and New Endophenotype Classes and Pathway Phenotypes, and A Digital Self. J Pers Med. 2022;12(3):403.

29. Niu M, Zhang Y, Zhang X, Yangyang C, Zhuang X, Li J, et al. Systems-biology-informed dissection of the clinical phenome of major depressive disorder: identification of subdomains and associated activated immune-inflammatory profiles. Preprint. ResearchGate; 2026.

30. Maes M, Moraes JB, Congio A, Vargas H, Nunes S. Research and Diagnostic Algorithmic Rules (RADAR) for mood disorders, recurrence of illness, suicidal behaviours, and the patient’s lifetime trajectory. Acta Neuropsychiatr. 2023;35(2):104–17.

31. Maes M, Jirakran K, Vasupanrajit A, Niu M, Zhou B, Stoyanov DS, et al. The recurrence of illness (ROI) index is a key factor in major depression that indicates increasing immune-linked neurotoxicity and vulnerability to suicidal behaviors. Psychiatry Res. 2024;339:116085.

32. Dai Q, Smith GD. Resilience to depression: Implication for psychological vaccination. Front Psychiatry. 2023;14:1071859.

33. Maes M, Niu M, Maes A, Luo Y, Yangyang C, Almulla AF, et al. Peripheral metabolic-redox signaling as a core mechanism of major depressive disorder: evidence from deep metabolomic phenotyping. Acta Neuropsychiatr. 2026;38:e26.

34. Sheehan DV, Lecrubier Y, Sheehan KH, Amorim P, Janavs J, Weiller E, et al. The Mini-International Neuropsychiatric Interview (M.I.N.I.): the development and validation of a structured diagnostic psychiatric interview for DSM-IV and ICD-10. J Clin Psychiatry. 1998;59 Suppl 20:22–33.

35. Vasupanrajit A, Maes M, Jirakran K, Tunvirachaisakul C. Complex Intersections Between Adverse Childhood Experiences and Negative Life Events Impact the Phenome of Major Depression. Psychol Res Behav Manag. 2024;17:2161–78.

36. Soto CJ, John OP. The next Big Five Inventory (BFI-2): Developing and assessing a hierarchical model with 15 facets to enhance bandwidth, fidelity, and predictive power. J Pers Soc Psychol. 2017;113(1):117–43.

37. Zhang B, Li YM, Li J, Luo J, Ye Y, Yin L, et al. The Big Five Inventory-2 in China: A Comprehensive Psychometric Evaluation in Four Diverse Samples. Assessment. 2022;29(6):1262–84.

38. Yu X, Zhang J. Factor analysis and psychometric evaluation of the Connor-Davidson Resilience Scale (CD-RISC) with Chinese people. Soc Behav Pers. 2007;35(1):19–30.

39. Alberti KG, Eckel RH, Grundy SM, Zimmet PZ, Cleeman JI, Donato KA, et al. Harmonizing the metabolic syndrome: a joint interim statement of the International Diabetes Federation Task Force on Epidemiology and Prevention; National Heart, Lung, and Blood Institute; American Heart Association; World Heart Federation; International Atherosclerosis Society; and International Association for the Study of Obesity. Circulation. 2009;120(16):1640–5.

40. Maes M, Hendriks D, Van Gastel A, Demedts P, Wauters A, Neels H, et al. Effects of psychological stress on serum immunoglobulin, complement and acute phase protein concentrations in normal volunteers. Psychoneuroendocrinology. 1997;22(6):397–409.

41. Maes M, Song C, Lin A, De Jongh R, Van Gastel A, Kenis G, et al. The effects of psychological stress on humans: increased production of pro-inflammatory cytokines and a Th1-like response in stress-induced anxiety. Cytokine. 1998;10(4):313–8.

42. Maes M, Van Bockstaele DR, Gastel A, Song C, Schotte C, Neels H, et al. The effects of psychological stress on leukocyte subset distribution in humans: evidence of immune activation. Neuropsychobiology. 1999;39(1):1–9.

43. Southwick SM, Bonanno GA, Masten AS, Panter-Brick C, Yehuda R. Resilience definitions, theory, and challenges: interdisciplinary perspectives. Eur J Psychotraumatol. 2014;5:25338.

44. Masten AS. Ordinary magic. Resilience processes in development. Am Psychol. 2001;56(3):227–38.

45. Ran L, Wang W, Ai M, Kong Y, Chen J, Kuang L. Psychological resilience, depression, anxiety, and somatization symptoms in response to COVID-19: A study of the general population in China at the peak of its epidemic. Soc Sci Med. 2020;262:113261.

46. Sydorenko AY, Kiel L, Spindler H. Resilience, psychosomatic health, and support needs of Ukrainian healthcare professionals in wartime: A cross-sectional study. J Psychosom Res. 2025;188:111995.

47. Davydov DM, Stewart R, Ritchie K, Chaudieu I. Resilience and mental health. Clin Psychol Rev. 2010;30(5):479–95.

48. Lau WKW. The role of resilience in depression and anxiety symptoms: A three-wave cross-lagged study. Stress Health. 2022;38(4):804–12.

49. Liu Z, Feng Y, Yan K, Shi W, Jiang Y, Liu J. Reciprocal relationship between resilience and depression: a 3-Year longitudinal study during the COVID-19 pandemic. Curr Psychol. 2024;43(12):11343–51.

50. Zhang Y, Zhang X, Niu M, Luo Y, Almulla AF, Maes A, et al. Deep lipidomic phenotyping identifies ceramide-centered lipotoxicity and depletion of plasmalogen-carnitine pathways in major depressive disorder: implications for precision medicine. Preprint. medRxiv; 2026.

51. Gulbins E, Palmada M, Reichel M, Lüth A, Böhmer C, Amato D, et al. Acid sphingomyelinase-ceramide system mediates effects of antidepressant drugs. Nat Med. 2013;19(7):934–8.

52. Zoicas I, Schumacher F, Kleuser B, Reichel M, Gulbins E, Fejtova A, et al. The Forebrain-Specific Overexpression of Acid Sphingomyelinase Induces Depressive-Like Symptoms in Mice. Cells. 2020;9(5):1244.

53. Reichel M, Rhein C, Hofmann LM, Monti J, Japtok L, Langgartner D, et al. Chronic Psychosocial Stress in Mice Is Associated With Increased Acid Sphingomyelinase Activity in Liver and Serum and With Hepatic C16:0-Ceramide Accumulation. Front Psychiatry. 2018;9:496.

54. Mühle C, Reichel M, Gulbins E, Kornhuber J. Sphingolipids in psychiatric disorders and pain syndromes. Handb Exp Pharmacol. 2013(216):431–56.

55. Garcia-Juarez MG, Alvarez-Salas BE, Ruiz-Higareda AF, Marino-Martinez IA, Perez-Maya AA. Ceramides and neuroinflammation as immunometabolic drivers and biomarkers of major depressive disorder, treatment-resistant depression, and suicidal vulnerability. Front Pharmacol. 2026;17:1805884.

56. Yan Y, Zhang Y, Liu M, Li L, Zheng Y. Neuroprotection vs. Neurotoxicity: The Dual Impact of Brain Lipids in Depression. Int J Mol Sci. 2025;26(6):2722.

57. Thakkar H, Vincent V, Chaurasia B. Ceramide signaling in immunity: a molecular perspective. Lipids Health Dis. 2025;24(1):225.

58. Bieberich E. Sphingolipids and lipid rafts: Novel concepts and methods of analysis. Chem Phys Lipids. 2018;216:114–31.

59. Varre JV, Holland WL, Summers SA. You aren’t IMMUNE to the ceramides that accumulate in cardiometabolic disease. Biochim Biophys Acta Mol Cell Biol Lipids. 2022;1867(6):159125.

60. Kalinichenko LS, Zoicas I, Mühle C, Kornhuber J, Müller CP. Sphingolipids in Emotional Well-Being. J Neurochem. 2026;170(2):e70379.

61. Valles-Colomer M, Falony G, Darzi Y, Tigchelaar EF, Wang J, Tito RY, et al. The neuroactive potential of the human gut microbiota in quality of life and depression. Nat Microbiol. 2019;4(4):623–32.

62. Michaudel C, Sokol H. The Gut Microbiota at the Service of Immunometabolism. Cell Metab. 2020;32(4):514–23.

63. Simpson CA, Diaz-Arteche C, Eliby D, Schwartz OS, Simmons JG, Cowan CSM. The gut microbiota in anxiety and depression - A systematic review. Clin Psychol Rev. 2021;83:101943.

64. Morais LH, Schreiber HL, IV, Mazmanian SK. The gut microbiota-brain axis in behaviour and brain disorders. Nat Rev Microbiol. 2021;19(4):241–55.

65. Wu J, Wang K, Wang X, Pang Y, Jiang C. The role of the gut microbiome and its metabolites in metabolic diseases. Protein Cell. 2021;12(5):360–73.

66. Kim N, Park B, Na N, Yun M. Gut microbiota in stress resilience and stress-induced anhedonia: Mechanistic links to reward circuitry. J Microbiol. 2026;64(11):e2609011.

67. Dmytriv TR, Storey KB, Lushchak VI. Intestinal barrier permeability: the influence of gut microbiota, nutrition, and exercise. Front Physiol. 2024;15:1380713.

68. Beurel E, Toups M, Nemeroff CB. The Bidirectional Relationship of Depression and Inflammation: Double Trouble. Neuron. 2020;107(2):234–56.

69. Beurel E. Stress in the microbiome-immune crosstalk. Gut Microbes. 2024;16(1):2327409.

70. Estrada-Valbuena JJ, Li C, Parra-Giraldo CM, Martínez-López R. The Emerging Role of Microbial Extracellular Vesicles in Neuroinflammation and Neurodegeneration. Medicine Bulletin. 2026;2(2):231–8.

71. Kurhaluk N, Kolodziejska R, Kaminski P, Tkaczenko H. Integrative Neuroimmune Role of the Parasympathetic Nervous System, Vagus Nerve and Gut Microbiota in Stress Modulation: A Narrative Review. Int J Mol Sci. 2025;26(23):11706.

72. Kargbo RB. Microbiome-Gut-Brain Axis Modulation: New Approaches in Treatment of Neuropsychological and Gastrointestinal Functional Disorders. ACS Med Chem Lett. 2023;14(6):692–5.

73. Kornhuber J, Muehlbacher M, Trapp S, Pechmann S, Friedl A, Reichel M, et al. Identification of novel functional inhibitors of acid sphingomyelinase. PLoS One. 2011;6(8):e23852.

74. Gulbins E, Li PL. Physiological and pathophysiological aspects of ceramide. Am J Physiol Regul Integr Comp Physiol. 2006;290(1):R11–26.

75. Thurston C, Murray AL, Franchino-Olsen H, Silima M, Hemady CL, Meinck F. Prospective Longitudinal Associations Between Adverse Childhood Experiences and Adult Mental Health Outcomes: Systematic Review and Meta-Analysis. Trauma Violence Abuse. 2026;27(4):1700–18.

76. van Bodegom M, Homberg JR, Henckens M. Modulation of the Hypothalamic-Pituitary-Adrenal Axis by Early Life Stress Exposure. Front Cell Neurosci. 2017;11:87.

77. Bunea IM, Szentágotai-Tătar A, Miu AC. Early-life adversity and cortisol response to social stress: a meta-analysis. Transl Psychiatry. 2017;7(12):1274.

78. Berens AE, Jensen SKG, Nelson CA, 3rd. Biological embedding of childhood adversity: from physiological mechanisms to clinical implications. BMC Med. 2017;15(1):135.

79. Agorastos A, Pervanidou P, Chrousos GP, Baker DG. Developmental Trajectories of Early Life Stress and Trauma: A Narrative Review on Neurobiological Aspects Beyond Stress System Dysregulation. Front Psychiatry. 2019;10:118.

80. O’Connor RC, Kirtley OJ. The integrated motivational–volitional model of suicidal behaviour. Philos Trans R Soc Lond B Biol Sci. 2018;373(1754):20170268.

81. Chen X, Jiang L, Liu Y, Ran H, Yang R, Xu X, et al. Childhood maltreatment and suicidal ideation in Chinese children and adolescents: the mediation of resilience. PeerJ. 2021;9:e11758.

82. Yang Y, Liu M, Cao N, Li X, Chen Z, Kelifa MO. School connectedness and psychological resilience as mediators in the relationship between childhood abuse and suicidal ideation among Chinese adolescents. Eur J Psychotraumatol. 2023;14(1):2172650.

## References for assays, biomarkers, and clinical phenotypes

[1] Niu M, Zhang Y, Zhang X, et al. Systems-biology-informed dissection of the clinical phenome of major depressive disorder: identification of subdomains and associated activated immune-inflammatory profiles. ResearchGate. 2026. 10.13140/RG.2.2.14630.08004

[2] Zhang Y, Zhang X, Niu M, et al. Deep Lipidomic Phenotyping Identifies Ceramide-Centered Lipotoxicity and Depletion of Plasmalogen-Carnitine Pathways in Major Depressive Disorder: Implications for Precision Medicine. medRxiv. 2026. Preprint. 10.64898/2026.02.01.26345328

[3] Maes M, Niu M, Almulla AF, et al. Systemic Fatty Acid Depletion and Lipotoxic Remodeling as Central Hubs in Major Depressive Disorder: Integrating Fatty Acids, Lipidomics, Metabolomics, and Inflammation. SSRN. 2026. Preprint. 10.2139/ssrn.6808726

[4] Meng C, Li J, Niu M, et al. Systems biology of gut microbiome dysbiosis in major depressive disorder: functional microbial modules associated with inflammation, illness severity, recurrence, and suicidal behavior. Molecular Medicine. 2026. 10.1186/s10020-026-01703-1

[5] Almulla AF, Niu M, Luo Y, et al. Increased oxidation susceptibility of HDL particles as a mechanistic signature of major depressive disorder. Advances in Redox Research. 2026;19:100163. 10.1016/j.arres.2026.100163

[6] Niu M, Luo Y, Yangyang C, et al. A shift toward proteolytic gut fermentation links systemic inflammation to clinical phenotypes in major depressive disorder. Progress in Neuro-Psychopharmacology and Biological Psychiatry. 2026;149:111900. 10.1016/j.pnpbp.2026.111900

[7] Chen T, Niu M, Luo Y, et al. The acute phase inflammatory response as a key determinant of reduced lipid-associated antioxidant defenses in Chinese patients with major depressive disorder. Brain, Behavior, and Immunity. 2026;138:106923. 10.1016/j.bbi.2026.106923

[8] Chen T, Luo Y, Niu M, et al. Metabolic hormone and adipokine alterations in major depressive disorder in relation to the acute-phase inflammatory response and early-life adversity. Communications Medicine. 2026. doi:10.1038/s43856-026-01686-4.

[9] Almulla AF, Thipakorn Y, Abo Algon AA, et al. Reverse cholesterol transport and lipid peroxidation biomarkers in major depression and bipolar disorder: A systematic review and meta-analysis. Brain, Behavior, and Immunity. 2023;113:374–388. 10.1016/j.bbi.2023.08.007

